# Epigenomic restriction of FGFR4 in human heart muscle

**DOI:** 10.64898/2026.12.08.26370006

**Authors:** Quang M. Dang, Nhung T. Nguyen, Hong Nhung T. Nguyen, Khuyen T. Tran, Thanh Hue T. Tran, Tung D. Nguyen, Reinel M. Alvarez Plasencia, Tien N. Thanh, Hung X. Nguyen, Kyu Sang Park, Maurizio Trevisan, Tuyet T. Nguyen

**Affiliations:** Institute of Developmental and Regenerative Medicine, Department of Physiology, Anatomy & Genetics, University of Oxford, United Kingdom; Department of Medical Genetics and Rare Diseases, Vinmec Times City International Hospital, Hanoi, Vietnam; College of Health Sciences, VinUniversity, Hanoi, Vietnam; Vinmec International Hospital, Hanoi, Vietnam; Innovations in Health Sciences, VinUniversity, Hanoi, Vietnam; Yonsei University Wonju College of Medicine, Wonju, Republic of Korea; Università Campus Bio-Medico di Roma, Rome, Italy

## Abstract

Fibroblast growth factor 23 (FGF23) induces cardiac hypertrophy through the receptor FGFR4 in rodent models of chronic kidney disease (CKD), motivating therapeutic targeting. However, FGFR4 availability in adult human cardiomyocytes remains unresolved. Transcriptomic, epigenomic, and proteomic analyses reveal restricted *FGFR4* mRNA expression and protein abundance in human and mouse ventricular cardiomyocytes. Multiple epigenomic modalities converge on a conserved, functionally characterised myogenic *FGFR4* enhancer that is repressed in cardiomyocytes but undergoes coordinated demethylation, chromatin opening, and acquisition of active enhancer marks during skeletal myogenesis. In a prospective CKD cohort without hypertrophy at enrolment, FGF23 shows little association with ventricular mass, whereas parathyroid hormone is associated with greater wall thickness. In failing hearts, particularly with concomitant renal impairment and hypertrophy, cardiomyocyte expression of parathyroid hormone’s target receptor *PTH1R* is elevated, while *FGFR4* expression remains restricted. These findings question the cellular premise of targeting FGF23–FGFR4 in CKD patients to ameliorate hypertrophy.

## Introduction

Left ventricular hypertrophy (LVH) is a common manifestation of cardiovascular disease in patients with chronic kidney disease (CKD)^1^. Amongst the changes in mineral metabolism that accompany declining kidney function, an increase in circulating fibroblast growth factor 23 (FGF23) has been strongly implicated in the development of LVH^2–4^. In rodent cardiomyocytes, FGF23 activates fibroblast growth factor receptor 4 (FGFR4) and the phospholipase Cγ–calcineurin–nuclear factor of activated T cells signalling pathway^5^. Cardiomyocyte-specific deletion of *Fgfr4* attenuates hypertrophy induced by FGF23 administration and reduces ventricular wall thickness and metabolic remodelling in mice with adenine-induced CKD^6,7^. These findings have provided a rationale for targeting FGFR4 to prevent cardiac hypertrophy in CKD. Other disturbances in mineral metabolism have also been implicated in CKD-associated hypertrophy. For example, phosphate regulates glutaminase 1 in cardiomyocytes, causing disrupted metabolism and potentiating CKD-induced hypertrophy^8^. These observations raise the question of whether individual components of mineral metabolism contribute to myocardial remodelling through distinct cellular mechanisms.

FGFR4 protein has been localised to α-actinin-positive cardiomyocytes in human myocardium^5^, and myocardial *FGFR4* expression has been associated with LVH in patients receiving dialysis^9^. FGF23 also promotes the activation and proliferation of cardiac fibroblasts under profibrotic conditions through FGFR4^10^. Given the therapeutic interest in FGFR4, it is critical to establish how its expression differs among myocardial cell populations and whether this distribution changes in disease. An understanding of the *cis*-regulatory architecture of *FGFR4* may further reveal how these differences in expression arise during development and are maintained in the adult myocardium.

The cellular targets of circulating factors are also relevant to the interpretation of their clinical associations. Left ventricular mass is determined by both myocardial wall thickness and chamber dimensions^11,12^, which reflect distinct, although interrelated, aspects of cardiac remodelling. Examining these anatomical components separately may reveal differences in the relationships of individual circulating factors with ventricular structure that are obscured when ventricular mass is considered alone.

Here, we integrate transcriptomic and epigenomic analyses at bulk and single-cell resolution^13,14^ to investigate the cellular distribution of FGFR4 expression and its *cis*-regulatory basis. Having identified consistently restricted *FGFR4* expression in ventricular cardiomyocytes in health and disease, we examine the developmental origins of this restriction by tracing the epigenomic dynamics of a conserved myogenic enhancer across cellular lineages. In a prospective cohort of adults with non-dialysis CKD, we examine how circulating FGF23 and other components of mineral metabolism relate to ventricular mass and its anatomical components. Participants without clinically recognised LVH or established cardiac disease were recruited to minimise the influence of pre-existing myocardial remodelling. Together, these findings reveal a potential regulatory constraint on direct FGF23–FGFR4 signalling in human cardiomyocytes, with implications for the therapeutic targeting of CKD-associated cardiac hypertrophy.

## Results

### Cell-type-specific expression of FGFR4 in the adult heart

The CKD–mineral and bone disorder (CKD–MBD) axis encompasses a network of circulating hormones and minerals whose dysregulation in CKD has been implicated in cardiac remodelling^15^. The myocardial response to these factors may depend on the cellular distribution of their cognate receptors and sensing proteins. We therefore profiled the expression of core receptors, co-receptors, and phosphate-sensing transporters involved in the CKD–MBD axis in a single-nucleus transcriptomic atlas of healthy and diseased human hearts (HeartMap)^13^. The most abundantly expressed CKD–MBD components on cardiomyocytes include another FGF receptor, *FGFR1,* and the phosphate transporter *SLC20A2*. Cell-type-specific patterns were also observed, including the expected adipocyte enrichment of *KLB,* encoding β-Klotho receptor, and the enriched expression of PTH1R, the receptor for parathyroid hormone (PTH) in mural cells (Fig. 1A). Of note, only 0.061% of the 724,971 ventricular cardiomyocyte nuclei in the atlas had detectable *FGFR4* expression, compared with 40.6% for *FGFR1* (Fig. 1A, Supplementary Table 1A). The assay-agnostic low expression of *FGFR4* in ventricular cardiomyocytes throughout cardiac regions and disease states was unexpected given its proposed role in cardiomyocyte hypertrophy (Supplementary Fig. 1A–D). Among 202 individuals from whom at least 100 ventricular cardiomyocyte nuclei were sampled, the median proportion of these nuclei with detectable *FGFR4* expression was 0.041% (interquartile range 0–0.098%). *FGFR4* expression was not detected in any ventricular cardiomyocyte nuclei from 81 individuals, and the highest detection frequency in an individual was 0.52%. By comparison, *FGFR1* expression was detected in a greater proportion of ventricular cardiomyocyte nuclei in every individual (Fig. 1B, Supplementary Table 1B).

**Fig. 1.**
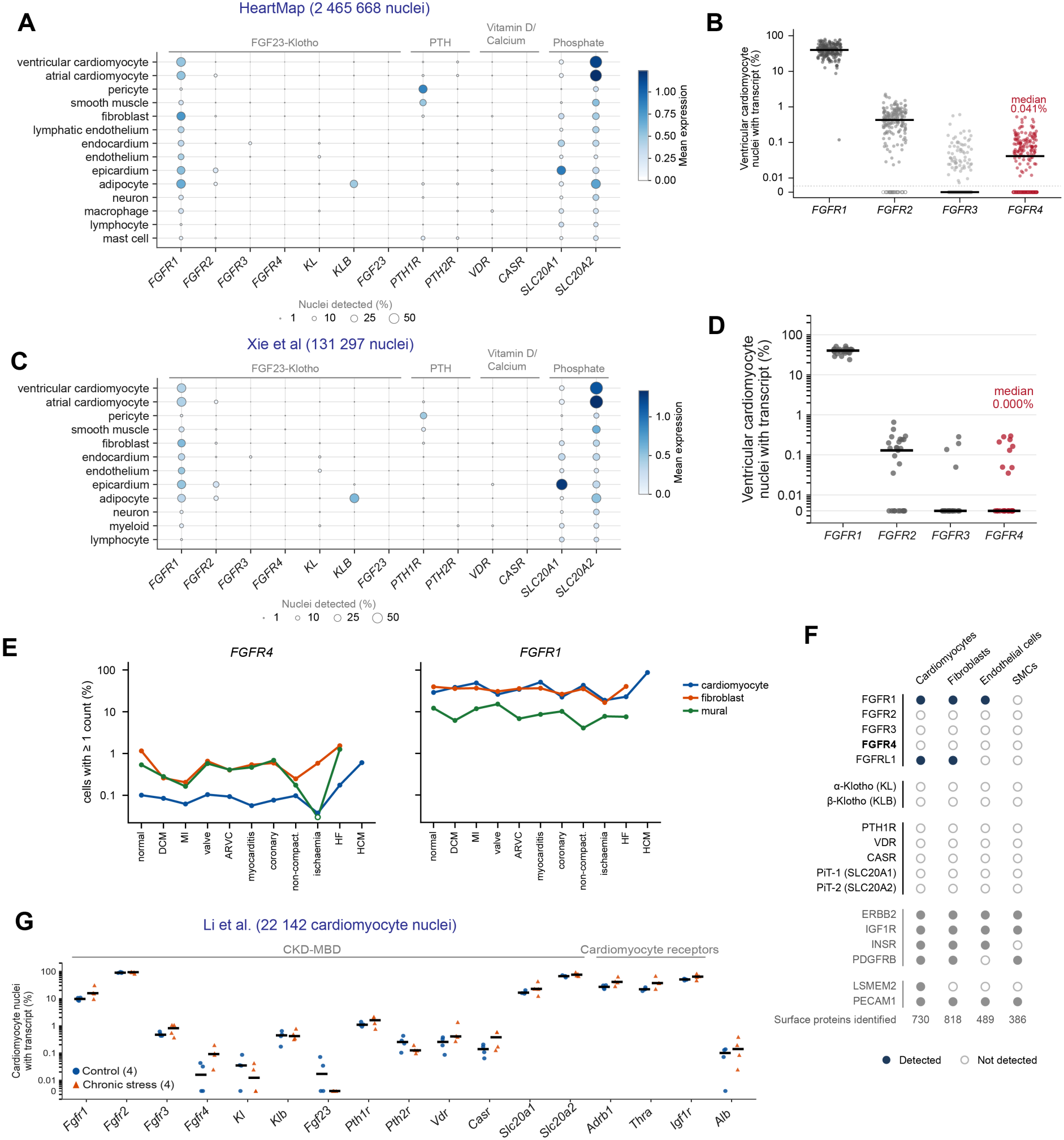
Expression of mineral-metabolism signalling genes across cardiac cell populations. **A**, Detection and mean expression of 13 genes of the CKD–MBD axis across the 14 annotated cardiac cell types in HeartMap (2,465,668 annotated nuclei). Genes are grouped as FGF23–Klotho signalling (*FGFR1*–*4*, *KL*, *KLB* and *FGF23*), PTH receptors (*PTH1R* and *PTH2R*), vitamin D and calcium sensing (*VDR* and *CASR*), and phosphate transport (*SLC20A1* and *SLC20A2*). Dot area denotes the percentage of nuclei with detectable expression and colour denotes mean normalised expression on a scale common to all genes. **B**, Detection of *FGFR1*–*4* in ventricular cardiomyocytes from HeartMap donors with at least 100 nuclei of this cell type. *n = 202*. **C**, The same 13 genes across 12 cardiac cell types in the independent human dataset^14^ (131,297 nuclei); colour denotes the mean of log-normalised counts on a scale common to all genes. **D**, Detection of *FGFR1*–*4* in ventricular cardiomyocytes from donors of that dataset analysed by disease state. *n = 27*. In **B** and **D**, each point represents one donor, horizontal bars indicate medians and points on the zero line indicate donors with no detection. **E**, Percentage of cells with at least one count of *FGFR4* (left) or *FGFR1* (right) in cardiomyocytes, fibroblasts and mural cells (pericytes and SMCs) among primary human heart cells in the CZ CELLxGENE Census, in each of the 11 conditions that include cardiomyocytes, ordered by decreasing number of cardiomyocytes. Open symbols denote zero detection. **F**, Detection of receptors, co-receptors, and transporters of the CKD–MBD axis in the cell-surface proteome of primary adult human cardiomyocytes, cardiac fibroblasts, endothelial cells, and SMCs^18^. Filled symbols denote proteins identified in a cell type and open symbols proteins not identified; receptor tyrosine kinases and cell-type markers are shown in grey for reference. The number of surface proteins identified in each cell type is given below. **G**, Detection of the same 13 genes, three cardiomyocyte receptor genes (*Adrb1*, *Thra* and *Igf1r*) and *Alb* (representing ambient RNA reference) in left ventricular cardiomyocyte nuclei (22,142 nuclei) from control and chronically stressed mice (*n = 4 per group*)^20^. Each point represents one mouse and horizontal bars indicate group medians. Detection is defined as a non-zero expression value in the published HeartMap matrix or at least one count in the other datasets. ARVC, arrhythmogenic right ventricular cardiomyopathy; CKD–MBD, chronic kidney disease–mineral and bone disorder; DCM, dilated cardiomyopathy; eGFR, estimated glomerular filtration rate; FGF23, fibroblast growth factor 23; FGFR, fibroblast growth factor receptor; HCM, hypertrophic cardiomyopathy; HF, heart failure; KL and KLB, α- and β-Klotho; MI, myocardial infarction; PTH, parathyroid hormone; PTH1R and PTH2R, parathyroid hormone 1 and 2 receptors; SMC, smooth muscle cell. Supplementary Tables 1 and 2 provide the underlying human expression measurements.

We obtained a similar distribution of *FGFR4* expression across myocardial cell populations in an independent study^14^. Across myocardial cell populations, *FGFR4* expression was universally low, albeit more frequently detected in cardiac fibroblasts and mural cells than in ventricular cardiomyocytes. *FGFR4* expression was detected in 0.050% of ventricular cardiomyocyte nuclei (Fig. 1C,D), consistent with HeartMap and reinforcing this receptor’s sparse cardiomyocyte presence. Expression was more frequent in vascular smooth muscle cells (SMCs; 0.77% of nuclei) and cardiac fibroblasts (0.41%; Supplementary Table 2A). We further examined *FGFR4* expression across studies, sequencing methods, anatomical regions, and disease states. Within a constituent study in which samples were processed using the same workflow^16^, *FGFR4* expression was detected in fewer than 0.1% of ventricular cardiomyocyte nuclei in both dilated and hypertrophic cardiomyopathy (Supplementary Fig. 1E and Supplementary Table 1C). In nine of the ten cardiac conditions in which cardiomyocytes, mural cells and fibroblasts were represented in the CZ CELLxGENE Census^17^, *FGFR4* expression was virtually absent and less frequently detected in cardiomyocytes than in the other two populations (Fig. 1E and Supplementary Fig. 1G).

The evidence prompted us to investigate the protein abundance of receptors for CKD–MBD effectors, including *FGFR4*. In a cell-surface proteome atlas of healthy adult human heart cells^18^, FGFR4 was not detected in cardiomyocytes, cardiac fibroblasts, endothelial cells or SMCs. Among the receptors, co-receptors and transporters of the CKD–MBD axis, only FGFR1 and FGFRL1, an FGF receptor that lacks an intracellular kinase domain, were detected on cardiomyocytes (Fig. 1F). An independent, whole-cell proteomic atlas of healthy adult human cell types^19^ showed the same FGFR4 absence in cardiomyocytes but presence in other cell types such as hepatocytes and proximal tubule cells, suggesting the absence is not due to assay limitation (Supplementary Fig. 1F). Thus, at the depth of current proteomic resources, FGFR4 is not detectable at the protein level in adult human cardiomyocytes.

Given the evidence implicating FGFR4 in cardiac hypertrophy in mice, we also examined *Fgfr4* expression in left ventricular cardiomyocytes from control and chronically stressed mice^20^. *Fgfr4* expression was detected in 10 of 22,142 cardiomyocyte nuclei (0.045%), a similar proportion to that observed in the two human datasets (Fig. 1G, Supplementary Fig. 1H). Thus, the restricted expression of FGFR4 in adult ventricular cardiomyocytes is a common feature of the human and mouse myocardium.

### Cell-type-specific regulatory architecture at the *FGFR4* locus

The differences in *FGFR4* expression among myocardial cell populations raised the question of how its expression is regulated. To identify candidate *cis*-regulatory elements, we examined 16 regulatory intervals within an 80-kb genomic region encompassing *FGFR4*. Six intervals (E2, X5, E7, E8, E15 and E16) corresponded to ENCODE candidate enhancers, exhibited chromatin accessibility and H3K4me1 enrichment in the adult left ventricle, and were linked to *FGFR4* by enhancer–gene prediction models^21–23^.

Whereas H3K4me1 marks both active and poised enhancers, enrichment for H3K27ac is associated with enhancer activation^24^. Among the six elements, E15 and E16 exhibited H3K27ac enrichment, whereas the remaining four exhibited predominantly H3K4me1-associated profiles. Examination of the three-dimensional chromatin architecture of the locus revealed that X5, E7 and E8 reside within a chromatin loop encompassing the *FGFR4* promoter, delineated by convergently oriented CTCF sites and detected in 28 cardiac Hi-C experiments. In contrast, E2, E15 and E16 localised to loop anchor regions, with E15 and E16 situated at the boundary of the adjacent chromatin neighbourhood containing *NSD1*. Together, these observations prioritised X5, E7 and E8 for further investigation (Fig. 2A and Supplementary Table 3).

**Fig. 2.**
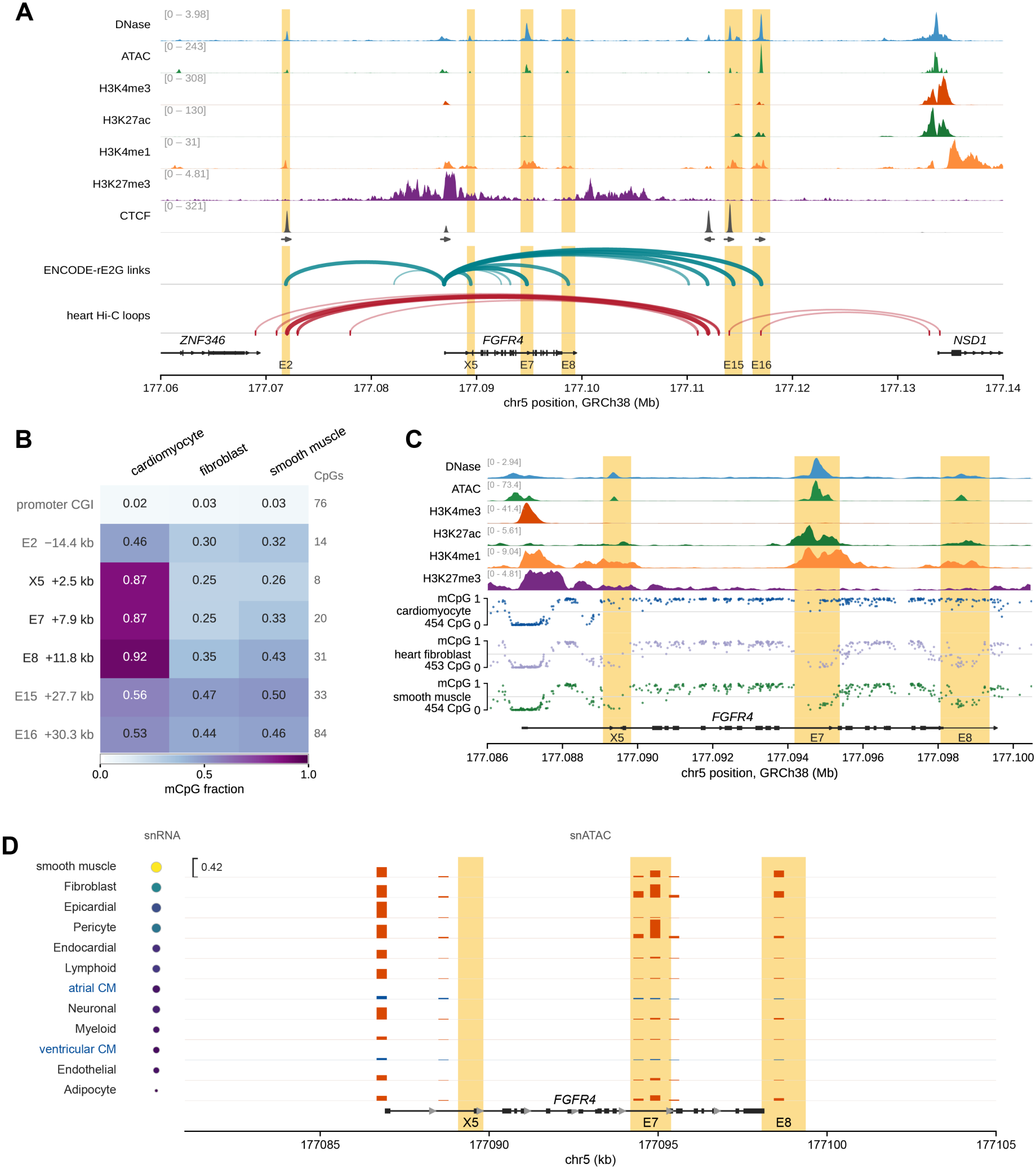
Cell-type-specific DNA methylation and chromatin accessibility at *FGFR4* regulatory elements. **A**, Genome tracks across an 80-kb region encompassing *FGFR4* (chr5:177,060,000– 177,140,000, GRCh38). DNase-seq, ATAC-seq, histone-modification, and CTCF tracks from adult left ventricular tissue are shown alongside ENCODE-rE2G predictions of regulatory links to *FGFR4* and chromatin loops called in heart Hi-C datasets (57 loop calls from 28 experiments, grouped by anchor position). Line weight increases with the number of experiments in which a loop was called. Arrows beneath the CTCF track indicate the orientation of CTCF motifs. Yellow bands mark the six candidate elements identified by the initial screen. Each signal track is displayed on the scale indicated. **B**, Mean CpG methylation fractions at the *FGFR4* promoter CpG island and the six candidates in sorted cardiomyocyte nuclei, cardiac fibroblasts and smooth muscle. The numbers to the right indicate the CpGs measured. Positions are given relative to the annotated start of *FGFR4*. The methylation profiles represent donor-merged populations. The smooth muscle methylation profile has no cardiac designation. **C**, Chromatin and individual CpG methylation tracks over the 14.5-kb region spanning X5, E7 and E8, the elements prioritised for further analysis. Each point denotes the methylation fraction of an individual CpG. **D**, *FGFR4* expression and chromatin accessibility across 12 cell types from the independent human multiomic study, ordered by *FGFR4* detection frequency. RNA dot size denotes detection frequency and colour denotes mean expression. Accessibility profiles show normalised counts over fixed 300-bp peak intervals on a shared scale (0–0.42 per 10,000 counts across deposited peaks). CGI, CpG island; CM, cardiomyocyte; CTCF, CCCTC-binding factor; mCpG, CpG methylation fraction; snATAC, single-nucleus assay for transposase-accessible chromatin. Supplementary Table 3 provides the selection criteria and measurements.

Cell-type-specific regulatory activity is often associated with differences in DNA methylation at enhancers^25^. We therefore examined the methylation profiles of the six elements in cardiomyocytes, cardiac fibroblasts and SMCs, the latter two selected because cardiac fibroblasts and vascular SMCs exhibited the highest *FGFR4* detection. X5, E7 and E8 were highly methylated in cardiomyocytes (mean CpG methylation fractions of 0.87, 0.87 and 0.92, respectively) but less methylated in cardiac fibroblasts (0.25, 0.25 and 0.35) and SMCs (0.26, 0.33 and 0.43). X5 and E7 are intragenic, whereas E8 spans the 3′ boundary of *FGFR4*. In contrast to these elements, the *FGFR4* promoter CpG island was hypomethylated across the three cell populations (Fig. 2B,C).

To investigate whether these epigenomic differences were also evident at single-nucleus resolution, we examined chromatin accessibility at the *FGFR4* locus in the independent human multiomic study^14^. Both E7 and E8 exhibited approximately tenfold higher accessibility in cardiac fibroblasts than in ventricular cardiomyocytes. E7 also exhibited greater accessibility in pericytes, and E8 in vascular SMCs, mirroring the differences in gene expression across these populations. No ATAC peak was called at X5 (Fig. 2D). Hence, the cell-type-specific expression of FGFR4 in the heart was accompanied by corresponding differences in DNA methylation and chromatin accessibility at its candidate enhancers.

### Developmental regulation of FGFR4 in cardiac and skeletal myogenic contexts

Several regulatory elements at the *FGFR4* locus have previously been characterised in myogenic cells^26–28^, including a myogenic enhancer at the 3′ end of *FGFR4* corresponding to E8^27^. Given the established role of FGFR4 in skeletal myogenesis, we examined whether the epigenomic profiles of the candidate regulatory elements differed between cardiac and skeletal myogenic contexts. E8 was enriched for H3K27ac in skeletal myoblasts and myotubes, whereas no appreciable H3K27ac enrichment was observed at this element in *in vitro* differentiated cardiomyocytes or adult left ventricular tissue (Fig. 3A).

**Fig. 3.**
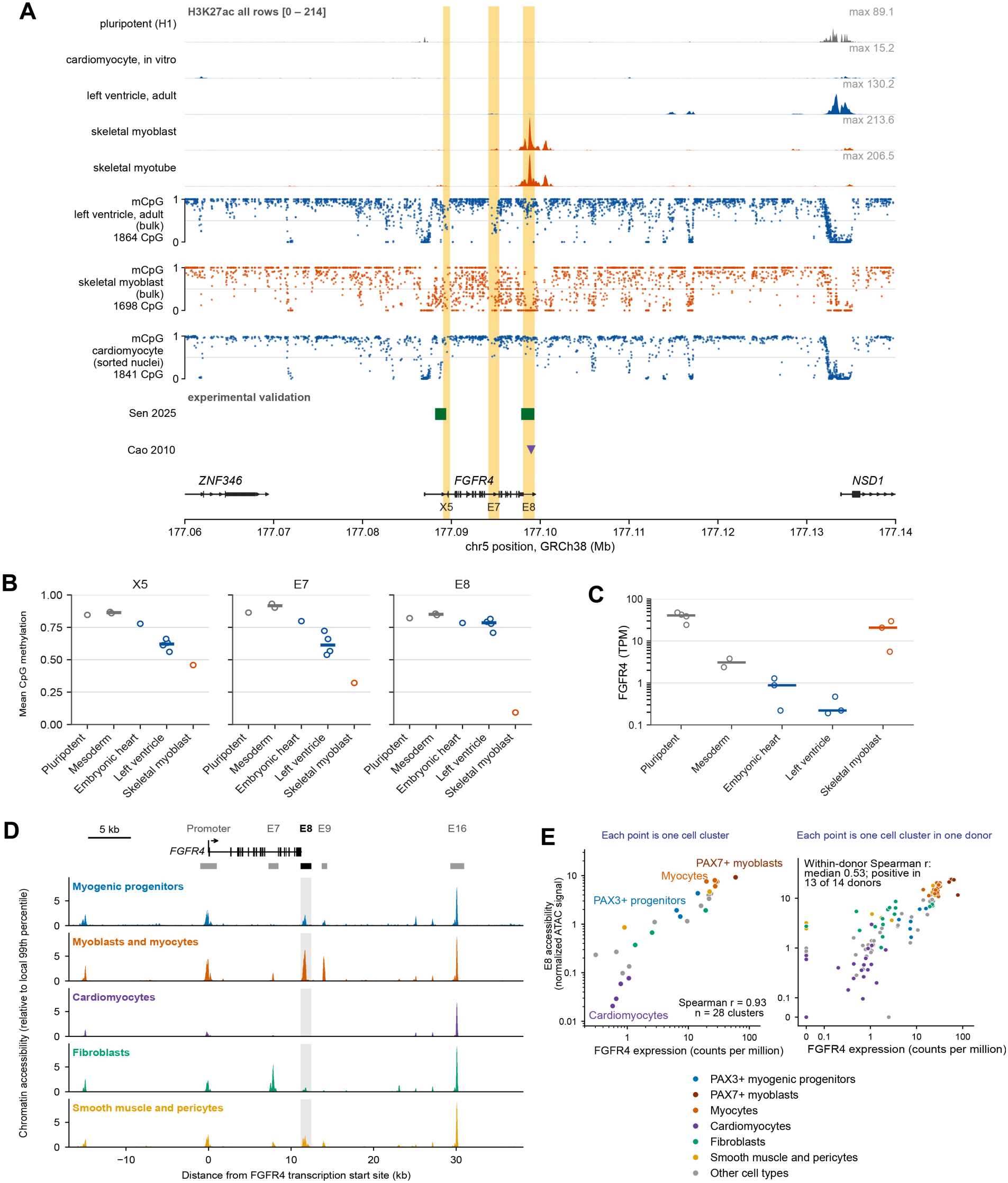
Developmental and lineage-specific regulation of *FGFR4*. **A**, H3K27ac profiles across the human *FGFR4* locus in pluripotent cells, cardiomyocytes differentiated *in vitro*, adult left ventricle, skeletal myoblasts and skeletal myotubes, alongside individual CpG methylation measurements in bulk adult left ventricle, skeletal myoblasts and sorted cardiomyocyte nuclei. The annotated myogenic regulatory sequences are based on differentially methylated regions reported by Sen et al.^26^ and previously characterised enhancers from Cao et al.^27^ (dark green, regions hypomethylated in skeletal muscle tissue; triangles, reporter elements of Cao et al.). The positions of the Cao reporter elements were inferred from the published offsets and do not denote the full cloned-fragment boundaries (Methods). **B**, Mean CpG methylation within X5, E7 and E8 in human pluripotent cells, mesoderm, embryonic heart, left ventricle and skeletal myoblasts. Each point represents one ENCODE methylation experiment. Horizontal bars indicate the median where multiple experiments were available. **C**, *FGFR4* expression across the five human populations examined in **B**, obtained from ENCODE gene-level RNA-seq quantifications (pluripotent cells, *n* = 4 experiments; mesoderm, *n* = 2; embryonic or fetal heart, *n* = 3; adult left ventricle, *n* = 3; skeletal myoblasts, *n* = 3). Each point denotes an experiment; horizontal bars indicate medians. The methylation and RNA profiles were obtained from separate experiments. **D**, Chromatin accessibility across the *FGFR4* locus in cell populations of fetal human skeletal muscle and heart from the Human Development Multiomic Atlas^29^. Each track is the mean across the cell clusters of a group (myogenic progenitors, 3 clusters; myoblasts and myocytes, 6; cardiomyocytes, 4; fibroblasts, 3; SMCs and pericytes, 2) of the ATAC signal of each cluster divided by the 99th percentile of its signal in 1-kb bins across the surrounding 2 Mb. Positions are given relative to the *FGFR4* transcription start site. E8 is shaded. **E**, E8 accessibility against *FGFR4* expression in the same atlas. Left, each point is one of 28 cell clusters; accessibility is the maximum ATAC signal within E8 relative to the local 99th percentile, and expression is given in pseudobulk counts per million. Right, each point is one cell cluster in one donor (118 points from 15 donors); accessibility is the number of fragments overlapping E8 per 1,000 fragments in the surrounding 2 Mb. The Spearman correlation is given across clusters (left) and as the median of the correlations calculated within each of the 14 donors contributing at least five clusters (right). Clusters in which a single donor contributed at least 90% of the cells were excluded. SMC, smooth muscle cell; TPM, transcripts per million. Supplementary Table 4 provides the human methylation and chromatin measurements.

Across human developmental contexts, X5, E7 and E8 were highly methylated in pluripotent cells, mesoderm and embryonic heart. In contrast, these elements exhibited lower methylation in skeletal myoblasts, with the largest difference observed at E8. The mean methylation fraction at E8 was 0.09 in skeletal myoblasts, compared with 0.78 in embryonic heart and 0.71–0.82 in postnatal left ventricular tissue. Within an approximately 430-bp region of E8, 14 consecutive CpGs were unmethylated in skeletal myoblasts (Fig. 3A,B and Supplementary Table 4). Correspondingly, median *FGFR4* expression was approximately 95-fold higher in skeletal myoblasts than in adult left ventricular tissue. *FGFR4* was also expressed in pluripotent cells, where E8 remained methylated, suggesting that distinct regulatory mechanisms govern its expression in pluripotent versus myogenic cells (Fig. 3C). Independent whole-genome bisulfite sequencing further corroborated the tissue specificity of E8 hypomethylation, identifying a hypomethylated region coinciding with E8 in psoas skeletal muscle relative to left ventricle, aorta, lung, adipose tissue and monocytes^26^. In that study, hypomethylation at the *FGFR4* locus was more extensive in myoblasts than in adult skeletal muscle and partially persisted in postnatal muscle after *FGFR4* expression had ceased. Hypomethylation at E8 thus appears to retain an epigenetic memory of skeletal myogenesis beyond the developmental window of *FGFR4* expression.

To resolve these differences at single-cell resolution, we examined paired chromatin accessibility and gene expression profiles from fetal human skeletal muscle and heart using the Human Development Multiomic Atlas^29^. Among the candidate enhancers, E8 exhibited the greatest accessibility in myoblasts and myocytes, where its signal exceeded that of the *FGFR4* promoter. E8 was also accessible in PAX3-positive myogenic progenitors, fibroblasts and mural cells, but exhibited negligible accessibility in cardiomyocytes (Fig. 3D). Across 28 cell clusters, chromatin accessibility at E8 was strongly correlated with *FGFR4* expression (Spearman ρ = 0.93, *P* = 3 × 10^−13^). Both quantities increased from PAX3-positive myogenic progenitors to PAX7-positive myoblasts and remained elevated in myocytes, spanning successive stages of skeletal myogenesis from early lineage specification to myogenic commitment and differentiation^30,31^. In contrast, cardiomyocytes exhibited negligible E8 accessibility and *FGFR4* expression (Fig. 3E). This relationship was reproduced at the level of individual donors. When the correlation was computed separately within each donor across its cell clusters, it was positive in 13 of 14 donors (median Spearman ρ = 0.53; Wilcoxon signed-rank *P* = 6 × 10^−4^; Fig. 3E).

To assess the evolutionary conservation of this developmental regulatory pattern, we examined the epigenomic landscape of the orthologous region at the mouse *Fgfr4* locus during embryonic heart and limb development (Supplementary Fig. 2A). Between embryonic days 10.5 and 15.5, the methylation fraction at this interval in the developing limb declined from 0.87 to 0.49, accompanied by an increase in *Fgfr4* expression from 0.60 to 11.95 TPM. Methylation and gene expression were inversely correlated across the six developmental stages examined (Spearman ρ = −0.94), whereas *Fgfr4* expression remained low in the developing heart (Supplementary Fig. 2B,C and Supplementary Table 5).

Together, these findings reveal contrasting developmental regulatory states of a conserved, functionally characterised myogenic enhancer. E8 remains methylated throughout cardiac development and lacks active chromatin features in cardiomyocytes, whereas skeletal myogenesis is accompanied by its demethylation, increased accessibility and H3K27ac enrichment. The convergence of these epigenomic features supports a developmental regulatory basis for restricted *FGFR4* expression in cardiomyocytes.

### Epigenomic restriction of FGFR4 in the diseased human myocardium

Having identified cell-type-specific differences in the epigenomic state of candidate enhancers, we investigated whether these differences extended to the broader chromatin landscape of the *FGFR4* locus in adult human myocardium. We used Paired-Tag data^14^ to compare histone H3 lysine 27 trimethylation (H3K27me3), associated with transcriptional repression^32^, and H3K27ac between cell types within individual human hearts. At the *FGFR4* locus, H3K27me3 was enriched in ventricular cardiomyocytes relative to fibroblasts (median 5.11-fold, 30 paired hearts, *P* = 1.9 × 10^−9^) and SMCs (median 2.79-fold, 18 paired hearts, *P* = 7.6 × 10^−6^), whereas H3K27ac was enriched in fibroblasts (median 4.73-fold, 29 paired hearts, *P* = 3.7 × 10^−9^) and SMCs (median 4.64-fold, 20 paired hearts, *P* = 5.7 × 10^−6^) relative to ventricular cardiomyocytes. The relationship for both marks was reversed at *MYH7*, a marker gene of cardiomyocytes (Fig. 4A and Supplementary Fig. 3A,B). These differences provide further evidence of a transcriptionally repressive chromatin state at *FGFR4* in human ventricular cardiomyocytes.

**Fig. 4.**
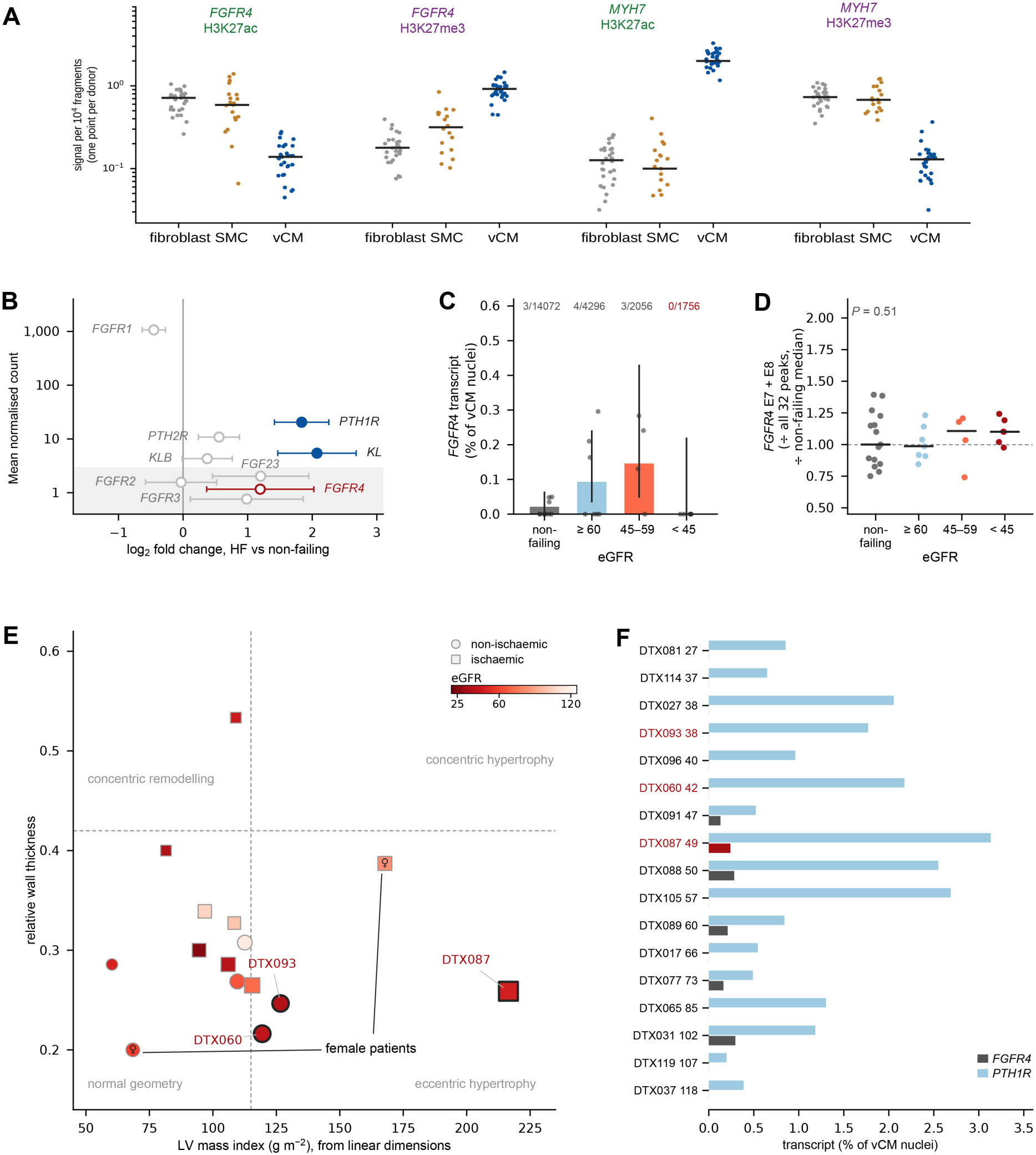
*FGFR4* chromatin state and expression in human myocardial disease. **A**, H3K27ac and H3K27me3 signals at the *FGFR4* and *MYH7* loci in fibroblasts, SMCs and ventricular cardiomyocytes, summed across two 15-kb bins per locus, normalised per 10,000 fragments and averaged over the nuclei of each cell type in each individual. Each point represents an individual with at least 30 nuclei of that cell type. Horizontal bars indicate medians, and values of zero are not shown on the logarithmic axis. In paired comparisons within individuals (two-sided Wilcoxon signed-rank tests), the median fibroblast-to-cardiomyocyte ratio for *FGFR4* H3K27ac was 4.73 (*n* = 29; *P* = 3.7 × 10^−9^) and the median cardiomyocyte-to-fibroblast ratio for *FGFR4* H3K27me3 was 5.11 (*n* = 30; *P* = 1.9 × 10^−9^). The corresponding ratios relative to SMCs were 4.64 (*n* = 20; *P* = 5.7 × 10^−6^) and 2.79 (*n* = 18; *P* = 7.6 × 10^−6^). **B**, Differential gene expression in ventricular cardiomyocytes from failing versus non-failing hearts (*n* = 17 and 10), showing mean normalised counts and log₂ fold changes obtained from the published DESeq2 analysis. Horizontal bars indicate the standard error of the log₂ fold change; filled symbols indicate adjusted *P* < 0.05. Shading indicates a mean normalised count below 3. **C**, *FGFR4* detection in ventricular cardiomyocyte nuclei from non-failing hearts and failing hearts stratified by estimated glomerular filtration rate (eGFR, ml/min/1.73 m²). Bars indicate pooled detection frequencies; vertical lines denote 95% Wilson confidence intervals. Labels give the number of positive nuclei over the total number examined, and points denote individual donors (non-failing, *n* = 10; heart failure with eGFR ≥ 60, *n* = 7; 45–59, *n* = 4; < 45, *n* = 6). **D**, Relative accessibility at the four called peaks within E7 and E8, expressed for each donor as a proportion of the summed signal across 32 peaks in the *FGFR4* and *PTH1R* genomic windows and scaled to the median of this proportion among non-failing donors (*n* = 15). Individual points denote donors; horizontal bars are medians. The Kruskal–Wallis test was used to compare the three heart-failure eGFR groups (*n* = 7, 4 and 6). **E**, Left ventricular mass index and relative wall thickness calculated from recorded ventricular dimensions in heart-failure donors with available measurements. Symbols denote heart-failure aetiology (circles, non-ischaemic; squares, ischaemic); colour denotes eGFR and symbol area increases with squared end-diastolic left ventricular diameter. The three donors with eGFR < 60 ml/min/1.73 m² and left ventricular hypertrophy are labelled, and the two female donors are marked. **F**, *FGFR4* and *PTH1R* detection in ventricular cardiomyocyte nuclei from individual heart-failure donors, ordered by eGFR (*n* = 17); the three donors labelled in **E** are highlighted in red. SMC, smooth muscle cell; vCM, ventricular cardiomyocyte; LV, left ventricular. Supplementary Tables 2B and 6 provide the differential-expression results and donor-level measurements.

We next asked whether the restriction of *FGFR4* expression in ventricular cardiomyocytes was maintained in failing hearts. *FGFR4* expression remained low in both conditions, and we found no evidence of differential expression (adjusted *P* = 0.33). By comparison, expression of other genes involved in CKD–MBD signalling, *KL* and *PTH1R*, was higher in ventricular cardiomyocytes from failing hearts (adjusted *P* = 0.0065 and 0.00033, respectively; Fig. 4B, Supplementary Table 2B). Given the proposed role of FGFR4 in CKD-associated cardiac hypertrophy, we then examined whether its expression differed according to kidney function in individuals with heart failure. *FGFR4* expression was infrequent across all groups and was undetectable in ventricular cardiomyocyte nuclei from the six individuals with an estimated glomerular filtration rate (eGFR) below 45 ml/min/1.73 m² (Fig. 4C). Similarly, we found no evidence of differential accessibility at E7 and E8 among the three heart failure groups stratified by eGFR (*P* = 0.51; Fig. 4D).

To examine *FGFR4* expression in individuals with both impaired kidney function and cardiac hypertrophy, we classified ventricular geometry using relative wall thickness and left ventricular mass index (LVMI) data obtained from the original study. All three individuals with eGFR below 60 ml/min/1.73 m² who met the criteria for LVH had eccentric hypertrophy (Fig. 4E). *FGFR4* expression was detected in only one of 758 ventricular cardiomyocyte nuclei sampled from these individuals; both chromatin accessibility at the *FGFR4* locus and gene expression remained extremely low (Fig. 4F, Supplementary Fig. 3C,D and Supplementary Table 6). In contrast, *PTH1R,* whose expression is elevated in failing hearts (Fig. 4B), was detected in all three individuals’ ventricular cardiomyocytes (Fig. 4F). These observations extend the evidence of restricted *FGFR4* expression to human ventricular cardiomyocytes in the context of coexisting renal impairment and cardiac hypertrophy.

### Associations of circulating mineral-metabolism factors with ventricular structure in CKD

FGF23–FGFR4 signalling has been implicated in cardiomyocyte hypertrophy in rodent models of CKD^5–7^. However, the restriction of FGFR4 expression in human ventricular cardiomyocytes at both the transcriptional and protein levels raises the possibility that the previously reported associations between circulating FGF23 and LVH^2–4^ arise, at least in part, through indirect mechanisms. As these mechanisms may influence ventricular geometry differently from direct hypertrophic signalling in cardiomyocytes, we sought to distinguish the associations of circulating FGF23 with myocardial wall thickness and chamber dimensions while minimising the influence of concomitant cardiovascular pathology. We therefore studied a prospective cohort of 200 adults with non-dialysis CKD (mean eGFR, 45.9 ml/min/1.73 m²) using echocardiography to disentangle associations between FGF23 and distinct anatomical features. Individuals with clinically recognised LVH, a diagnosis of hypertension, or established cardiac disease were excluded at screening.

Echocardiography was performed at baseline, 12 and 24 months and yielded 523 observations (Fig. 5A, Supplementary Fig. 4 and Supplementary Table 7). The cohort was relatively young (mean age, 44 years) and lean (mean body mass index, 21.6 kg/m²), with a mean blood pressure of 131/77 mm Hg despite impaired renal function (Table 1), limiting the potential influence of age-related cardiovascular changes, obesity, and pressure overload on ventricular remodelling. At baseline, 94.5% of participants with echocardiographic measurements were free of LVH according to sex-specific quantitative criteria.

**Fig. 5.**
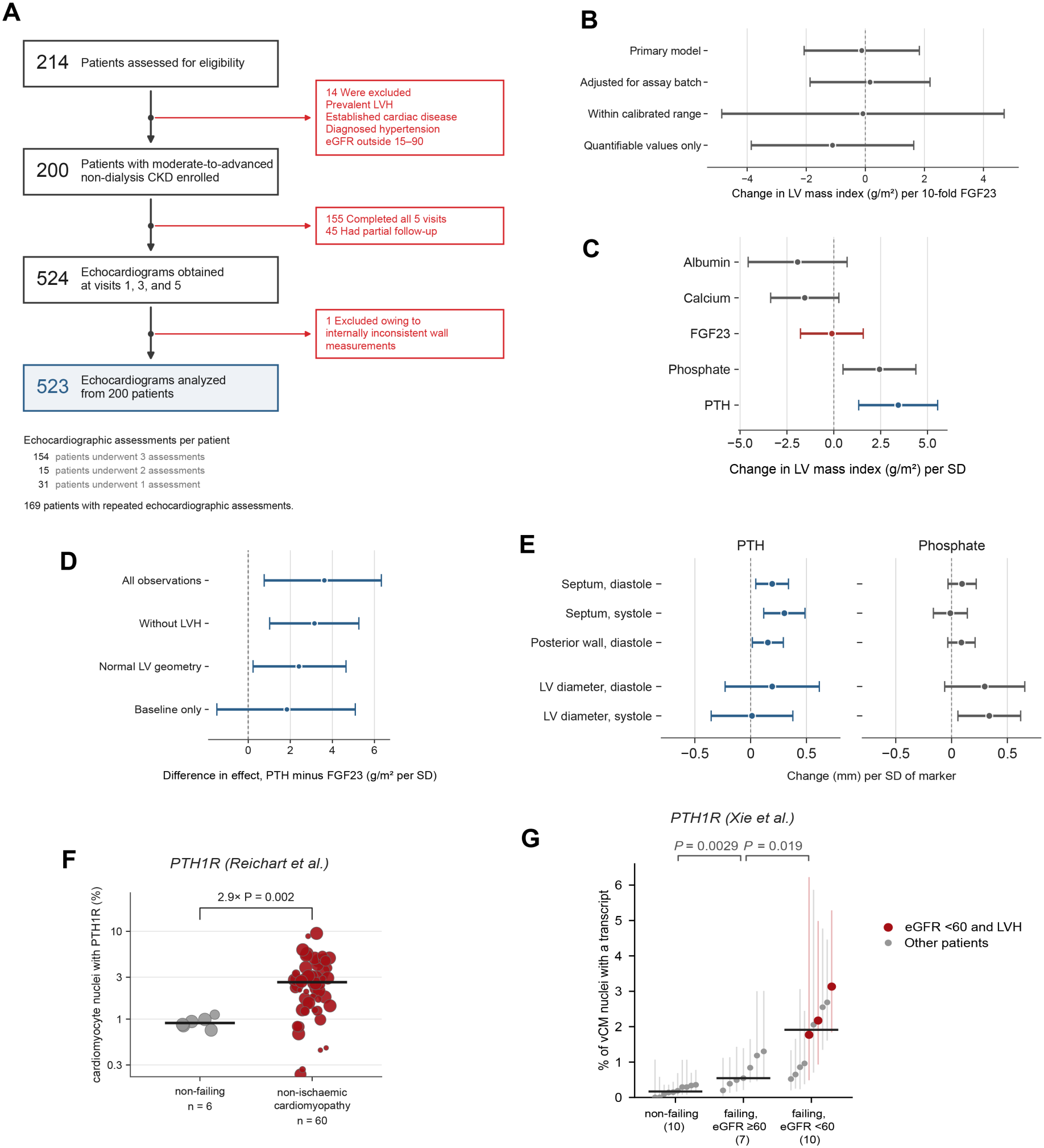
Circulating mineral-metabolism markers and ventricular structure in adults with non-dialysis CKD, and cardiomyocyte *PTH1R* expression in heart failure. **A**, Participant recruitment and follow-up, with echocardiographic assessments at baseline, 12 and 24 months. **B**, Adjusted difference in left ventricular mass index (LVMI, g/m²) per tenfold higher FGF23 concentration, with sensitivity analyses addressing assay batch and quantification limits. **C**, Adjusted differences in LVMI per standard deviation (SD) of each circulating marker. **D**, Difference between the standardised PTH and FGF23 coefficients from models including both hormones (PTH minus FGF23). Confidence intervals were obtained from 2,000 participant-level bootstrap resamples. **E**, Adjusted differences in septal thickness, posterior wall thickness and left ventricular internal diameter (mm) per SD higher PTH or phosphate, with both markers included in the model. **B–E**, Linear regression models were adjusted for age, sex, body mass index, systolic and diastolic blood pressure, heart rate and eGFR, and included 523 echocardiograms from 200 participants except in restricted analyses (Supplementary Tables 8B and 9B). FGF23 and PTH concentrations were log_10_-transformed before standardisation. Points denote coefficient estimates or contrasts and horizontal bars denote 95% confidence intervals accounting for repeated observations within individuals. **F**, Percentage of cardiomyocyte nuclei with detectable *PTH1R* expression in each donor of a single study^33^, comparing non-failing hearts (*n* = 6 donors) with non-ischaemic cardiomyopathy (*n* = 60; dilated cardiomyopathy, 51; arrhythmogenic right ventricular cardiomyopathy, 8; non-compaction cardiomyopathy, 1). Symbol area increases with the number of cardiomyocyte nuclei and horizontal bars indicate medians; the ratio of the medians and the *P* value of a two-sided Mann–Whitney test are shown. One donor with cardiomyopathy and no detection is not shown on the logarithmic axis. **G**, Percentage of ventricular cardiomyocyte nuclei with detectable *PTH1R* expression in each donor of the human multiomic study^14^: non-failing hearts (*n* = 10) and failing hearts with an eGFR of at least 60 (*n* = 7) or below 60 ml/min/1.73 m² (*n* = 10). Vertical lines denote the 95% Wilson confidence interval for each donor and horizontal bars indicate group medians; *P* values are from two-sided Mann–Whitney tests. Red symbols mark the three donors with an eGFR below 60 ml/min/1.73 m² and LVH. CKD, chronic kidney disease; eGFR, estimated glomerular filtration rate; FGF23, fibroblast growth factor 23; LV, left ventricular; LVH, left ventricular hypertrophy; PTH, parathyroid hormone; PTH1R, parathyroid hormone 1 receptor; vCM, ventricular cardiomyocyte. Supplementary Tables 6–10 provide supporting clinical and expression data.

**Table 1.**
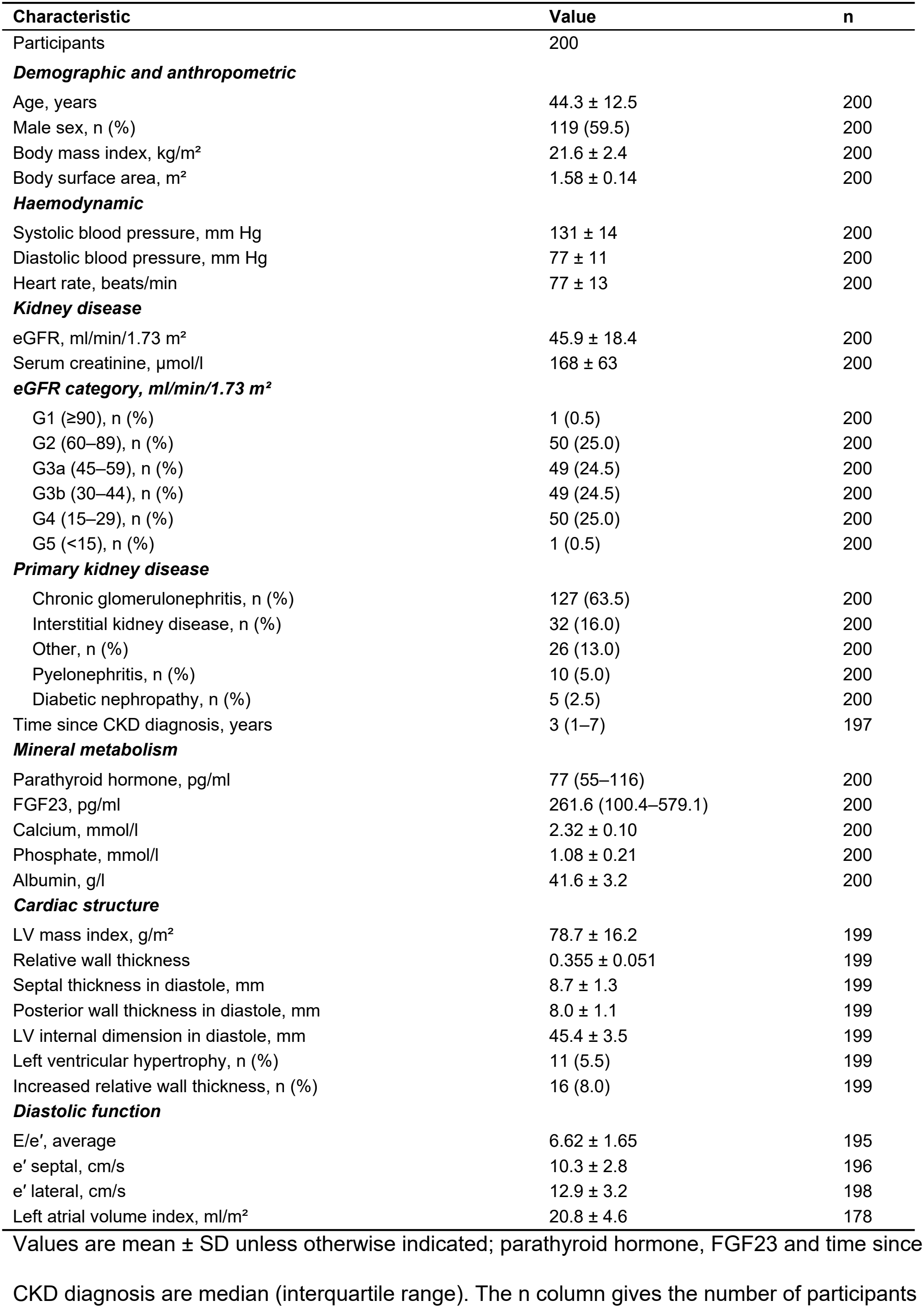
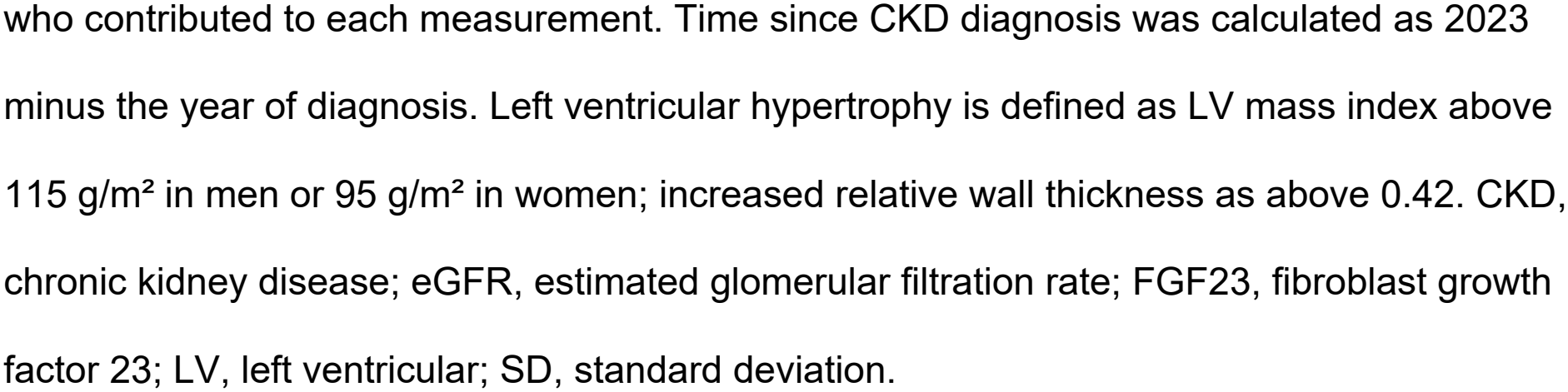
Baseline characteristics of the study cohort.

| **Characteristic** | **Value** | **n** |
|---|---|---|
| Participants | 200 |  |
| ***Demographic and anthropometric*** |  |  |
| Age, years | 44.3 ± 12.5 | 200 |
| Male sex, n (%) | 119 (59.5) | 200 |
| Body mass index, kg/m<sup>2</sup> | 21.6 ± 2.4 | 200 |
| Body surface area, m<sup>2</sup> | 1.58 ± 0.14 | 200 |
| ***Haemodynamic*** |  |  |
| Systolic blood pressure, mm Hg | 131 ± 14 | 200 |
| Diastolic blood pressure, mm Hg | 77 ± 11 | 200 |
| Heart rate, beats/min | 77 ± 13 | 200 |
| ***Kidney disease*** |  |  |
| eGFR, ml/min/1.73 m<sup>2</sup> | 45.9 ± 18.4 | 200 |
| Serum creatinine, µmol/l | 168 ± 63 | 200 |
| ***eGFR category, ml/min/1.73 m<sup>2</sup>*** |  |  |
| G1 (≥90), n (%) | 1 (0.5) | 200 |
| G2 (60–89), n (%) | 50 (25.0) | 200 |
| G3a (45–59), n (%) | 49 (24.5) | 200 |
| G3b (30–44), n (%) | 49 (24.5) | 200 |
| G4 (15–29), n (%) | 50 (25.0) | 200 |
| G5 (<15), n (%) | 1 (0.5) | 200 |
| ***Primary kidney disease*** |  |  |
| Chronic glomerulonephritis, n (%) | 127 (63.5) | 200 |
| Interstitial kidney disease, n (%) | 32 (16.0) | 200 |
| Other, n (%) | 26 (13.0) | 200 |
| Pyelonephritis, n (%) | 10 (5.0) | 200 |
| Diabetic nephropathy, n (%) | 5 (2.5) | 200 |
| Time since CKD diagnosis, years | 3 (1–7) | 197 |
| ***Mineral metabolism*** |  |  |
| Parathyroid hormone, pg/ml | 77 (55–116) | 200 |
| FGF23, pg/ml | 261.6 (100.4–579.1) | 200 |
| Calcium, mmol/l | 2.32 ± 0.10 | 200 |
| Phosphate, mmol/l | 1.08 ± 0.21 | 200 |
| Albumin, g/l | 41.6 ± 3.2 | 200 |
| ***Cardiac structure*** |  |  |
| LV mass index, g/m<sup>2</sup> | 78.7 ± 16.2 | 199 |
| Relative wall thickness | 0.355 ± 0.051 | 199 |
| Septal thickness in diastole, mm | 8.7 ± 1.3 | 199 |
| Posterior wall thickness in diastole, mm | 8.0 ± 1.1 | 199 |
| LV internal dimension in diastole, mm | 45.4 ± 3.5 | 199 |
| Left ventricular hypertrophy, n (%) | 11 (5.5) | 199 |
| Increased relative wall thickness, n (%) | 16 (8.0) | 199 |
| ***Diastolic function*** |  |  |
| E/e′, average | 6.62 ± 1.65 | 195 |
| e′ septal, cm/s | 10.3 ± 2.8 | 196 |
| e′ lateral, cm/s | 12.9 ± 3.2 | 198 |
| Left atrial volume index, ml/m<sup>2</sup> | 20.8 ± 4.6 | 178 |

Values are mean ± SD unless otherwise indicated; parathyroid hormone, FGF23 and time since CKD diagnosis are median (interquartile range). The n column gives the number of participants who contributed to each measurement. Time since CKD diagnosis was calculated as 2023 minus the year of diagnosis. Left ventricular hypertrophy is defined as LV mass index above 115 g/m<sup>2</sup> in men or 95 g/m<sup>2</sup> in women; increased relative wall thickness as above 0.42. CKD, chronic kidney disease; eGFR, estimated glomerular filtration rate; FGF23, fibroblast growth factor 23; LV, left ventricular; SD, standard deviation.

We first examined the association between circulating FGF23 concentrations and LVMI measured at the same visit, accounting for clinical covariates and repeated observations within individuals. A tenfold higher FGF23 concentration was associated with a difference in LVMI of −0.12 g/m² (95% confidence interval (CI) −2.07 to 1.83). Measured FGF23 concentrations correlated inversely with eGFR (Spearman ρ = −0.38). The estimates remained close to zero when accounting for assay batch or restricting the analysis to concentrations within the calibrated range (Fig. 5B, Supplementary Fig. 5A–C and Supplementary Table 8).

The differences in expression of CKD–MBD-related receptors across myocardial cell populations (Fig. 1) raised the broader question of whether individual components of the CKD– MBD axis differ in their relationships with ventricular remodelling. We therefore compared their associations with LVMI on a common standardised scale. Notably, a one-standard-deviation (SD) higher log_10_ PTH concentration was associated with 3.44 g/m² greater LVMI (95% CI 1.33– 5.54), and the corresponding estimates for phosphate and log_10_ FGF23 were 2.44 g/m² (95% CI 0.49–4.38) and −0.10 g/m² (95% CI −1.78 to 1.57), respectively (Fig. 5C and Supplementary Table 9A). The association with phosphate is consistent with the role of phosphate in GLS1-dependent metabolic remodelling and cardiomyocyte hypertrophy in male mice with CKD^8^. We next included PTH and FGF23 in the same model to compare their associations directly. The difference between their standardised coefficients was 3.62 g/m² (participant-bootstrap 95% CI 0.76–6.33; PTH minus FGF23). This difference persisted when the analysis was restricted to observations with normal ventricular geometry (Fig. 5D and Supplementary Table 9B).

The association between circulating PTH and LVMI was consistent across study visits and evident both between and within individuals. Within individuals, a tenfold increase in PTH concentration was associated with a 7.58 g/m² greater LVMI (95% CI 0.50–14.67). The association persisted after exclusion of observations with LVH, among observations with normal ventricular geometry, and after further adjustment for FGF23, phosphate and calcium. Across all observations, the association was stronger at higher PTH concentrations, with evidence of non-linearity (*P* = 0.032; Supplementary Fig. 5D,E and Supplementary Table 10A,C).

Given the possibility that circulating regulators of mineral metabolism influence ventricular structure through distinct biological mechanisms, we examined ventricular wall thickness and chamber dimensions separately in models that included the two CKD–MBD components positively associated with LVMI, PTH and phosphate. Higher circulating PTH concentrations were associated with greater interventricular septal thickness in both diastole and systole, and greater posterior wall thickness in diastole. In contrast, the clearest association with phosphate was with end-systolic internal diameter (Fig. 5E and Supplementary Table 9C,D). Thus, the association between PTH and LVMI was accompanied by greater myocardial wall thickness, whereas that of phosphate was more evident in ventricular chamber dimensions.

Given the association between circulating PTH and myocardial wall thickness, we investigated whether cardiomyocyte expression of its receptor, *PTH1R*, differed according to disease state. Within a single cohort^33^, *PTH1R* was detected in a median of 2.63% of cardiomyocyte nuclei per donor in hearts with non-ischaemic cardiomyopathy, compared with 0.90% in non-failing hearts (*P* = 0.002; Fig. 5F). This increase was not accompanied by increased detection of mural or stromal cell markers or greater sequencing depth, arguing against ambient RNA contamination as an explanation for the difference (Supplementary Fig. 6A,B). Given the association between circulating PTH and ventricular wall thickness in our clinical cohort, we examined whether cardiomyocyte *PTH1R* expression varied with renal function and LVH. The proportion of nuclei with detectable *PTH1R* expression was higher in failing hearts with preserved renal function than in non-failing hearts (median, 0.54% versus 0.17%; *P* = 0.003) and increased further in the presence of renal impairment (1.91%; *P* = 0.019; Fig. 5G). Among donors with echocardiographic data, renal impairment and LVH were each independently associated with approximately twofold higher odds of detectable *PTH1R* expression, with the highest proportion observed in individuals with both conditions (Supplementary Fig. 6C). No corresponding differences were observed for the CKD–MBD receptor with highest cardiomyocyte expression, *FGFR1* (Supplementary Fig. 6D). Thus, whereas *FGFR4* expression remained restricted in ventricular cardiomyocytes during myocardial disease, *PTH1R* was detected more frequently in failing hearts, particularly in those with concomitant renal impairment and LVH.

## Discussion

The identification of FGFR4 as a mediator of FGF23-induced cardiomyocyte hypertrophy has provided a rationale for its therapeutic inhibition in CKD^2,5–7^. Here, we identify a cell-type-specific epigenomic architecture associated with restricted *FGFR4* expression in ventricular cardiomyocytes and trace the establishment of this regulatory state to cardiac development. Together with the differential associations of circulating FGF23 and PTH with ventricular structure, our findings question the general applicability of a direct cardiomyocyte FGF23–FGFR4 mechanism to human CKD.

The restricted expression of *FGFR4* in ventricular cardiomyocytes was consistently observed across independent transcriptomic datasets, sequencing platforms, and species. Whilst low transcription does not necessarily imply low protein abundance, FGFR4 was not detected in the cardiomyocyte surface or whole-cell proteome, despite the detection of FGFR1 in cardiomyocytes and FGFR4 in other human cell types. Another possibility is that FGFR4 expression is induced during myocardial disease. However, restricted transcription and chromatin accessibility at the *FGFR4* locus extended to failing hearts, including those from individuals with concomitant renal impairment and LVH. By comparison, the expression of other receptors involved in mineral metabolism, notably *PTH1R*, was higher in failing cardiomyocytes. The restriction of *FGFR4* expression therefore cannot be readily explained by either the limitations of individual measurement techniques or the analysis of healthy myocardium alone.

The epigenomic landscape of the *FGFR4* locus provides a biological basis for this restriction. Of particular interest is E8, a previously characterised myogenic enhancer at the 3′ end of *FGFR4*^27^. Whereas E8 remains methylated from pluripotency through cardiac development, its demethylation and acquisition of chromatin accessibility during skeletal myogenesis coincide with increased *FGFR4* expression. This relationship was evident across human myogenic cell populations at single-cell resolution and at the orthologous locus during mouse limb development. Together with the enrichment of repressive histone modifications at the *FGFR4* locus in adult ventricular cardiomyocytes, these findings suggest that restricted *FGFR4* expression reflects a regulatory programme established during cardiac development rather than a transient feature of the adult myocardium.

These observations warrant a distinction between the capacity of FGFR4 to mediate hypertrophy and the extent to which this mechanism operates in humans. Cardiomyocyte-specific deletion of *Fgfr4* attenuates hypertrophy in rodent models^6,7^, and the persistence of a hypertrophic response following incomplete deletion suggests that residual receptor expression may sustain signalling under certain experimental conditions^6^. However, previous evidence of FGFR4 protein expression in the human myocardium relies principally on immunoreactivity and analyses of myocardial lysates^5,9^, which do not establish receptor abundance at the cardiomyocyte surface. Moreover, elevated circulating FGF23 has not consistently induced LVH in animal models^34,35^. In humans, Mendelian randomisation has provided little evidence of an association between genetically predicted FGF23 and ventricular mass^36^, although an association with heart failure with preserved ejection fraction has been reported among individuals genetically predisposed to reduced kidney function^37^. The cardiac consequences of elevated FGF23 may therefore depend on concomitant pathological processes, indirect signalling mechanisms, or receptor usage under different biochemical conditions. In this regard, the detection of FGFR1 at the cardiomyocyte surface is noteworthy, given the capacity of soluble α-Klotho to modulate receptor-dependent responses to FGF23^38^.

This possibility motivated our examination of ventricular structure in individuals with CKD selected to minimise the influence of established cardiovascular pathology, obesity and pressure overload. Whilst previous studies have associated elevated FGF23 with both prevalent and incident LVH^2–4^, circulating FGF23 showed little association with LVMI in our cohort. By comparison, PTH was associated with LVMI both between and within individuals, including in the absence of overt LVH. The association was more evident at higher PTH concentrations, consistent with the non-linear relationship reported in the Tromsø Study^39^.

Elevated PTH was also associated with greater ventricular mass and incident heart failure in the Multi-Ethnic Study of Atherosclerosis^40^. Our findings extend these observations by distinguishing the associations of PTH and FGF23 within the same population and by demonstrating that the association with PTH predominantly concerns myocardial wall thickness. The distinct anatomical associations of PTH and phosphate further illustrate how LVMI alone may obscure differences in the myocardial consequences of disrupted mineral metabolism.

Although trophic effects of PTH on cardiomyocytes have long been recognised^41^, their relevance to human disease remains incompletely understood. Of particular interest, Monego et al. reported increased PTH1R immunoreactivity in human ventricular cardiomyocytes in association with ischaemic injury and hypertrophy^42^. Our findings corroborate and extend these observations to non-ischaemic cardiomyopathy and identify renal impairment and LVH as additional correlates of cardiomyocyte *PTH1R* expression. Thus, whereas *FGFR4* expression remained restricted during myocardial disease, the clinical association of PTH with ventricular wall thickness was accompanied by evidence of disease-associated regulation of its receptor.

Although paricalcitol substantially suppressed circulating PTH without reducing ventricular mass in the PRIMO and OPERA trials^43,44^, both trials investigated established hypertrophy in predominantly hypertensive populations using an intervention that was not selective for PTH signalling. The contribution of PTH–PTH1R signalling to earlier stages of myocardial remodelling therefore remains an important question.

The integration of molecular evidence across measurement modalities, developmental stages, and disease states provides a means of evaluating whether the biological premises of experimentally established disease mechanisms hold in human disease. Such an approach may complement the use of human genetic evidence in the identification and prioritisation of therapeutic targets^45^. The present analyses establish the cellular distribution and epigenomic regulation of *FGFR4* expression but do not resolve the signalling capacity of FGFR4 at low abundance or establish the functional contribution of individual regulatory elements. Advanced uraemic cardiomyopathy remains underrepresented in the available molecular datasets, and functional investigation in this disease context is constrained by the availability of human myocardial tissue. The temporal relationship between cardiomyocyte *PTH1R* expression and myocardial remodelling, and its correspondence with receptor protein abundance, also remain unresolved.

Our findings motivate a reassessment of the cellular mechanisms through which disturbances in mineral metabolism contribute to cardiac remodelling in CKD. More broadly, the tissue-specific actions of circulating factors depend not only on their concentrations but also on the cellular distribution and regulation of their receptors. Understanding how receptor expression is established during development and modified in disease is therefore fundamental to defining the cellular basis of disease mechanisms and informing their therapeutic targeting.

## Methods

Further methodological detail is provided in Supplementary Methods 1–10.

### Human cardiac single-nucleus atlas

We analysed the published integrated single-nucleus atlas of Datar et al.^13^ (HeartMap; 2,479,674 cardiac nuclei from 209 individuals, nine studies, eight cardiac regions and seven disease states), retaining its quality control, integration and cell-type annotations. For 13 genes of the CKD–MBD axis (*FGFR1*, *FGFR2*, *FGFR3*, *FGFR4*, *KL* (α-Klotho), *KLB* (β-Klotho), *FGF23*, *PTH1R*, *PTH2R*, *VDR*, *CASR*, *SLC20A1* and *SLC20A2*), detection was summarised as the percentage of annotated nuclei with a non-zero value in the published normalised expression matrix, alongside mean normalised expression. 14,006 nuclei without a cell-type annotation were excluded, leaving 2,465,668 nuclei in 14 cell types. Detection in ventricular cardiomyocytes was also calculated separately for each individual with at least 100 nuclei of this cell type (202 donors; 724,615 of 724,971 nuclei). Detection was recalculated within each constituent study, library chemistry, cardiac region and disease state, and the comparison of disease states in ventricular cardiomyocytes was restricted to one constituent study^16^ to avoid technical heterogeneity (Supplementary Fig. 1A–E and Supplementary Methods 4).

To examine expression across a broader set of cardiac conditions, we analysed all primary human heart cells in the CZ CELLxGENE Census^17^ (release 2025-11-08). Disease annotations with at least 800 cells were retained, and cells were grouped by their harmonised cell-type labels; 11 conditions included cardiomyocytes (2.88 million cells with a resolved cell class). Detection of *FGFR4* and *FGFR1* was calculated for each condition as the percentage of cells with at least one count in cardiomyocytes, fibroblasts and mural cells (pericytes and SMCs; 1.86 million cells; Fig. 1E and Supplementary Fig. 1G).

Cardiomyocyte *PTH1R* expression in cardiomyopathy was examined within a single dataset^33^, so that non-failing and diseased hearts had been processed in one study. For each donor with at least 50 cardiomyocyte nuclei, we calculated the percentage of these nuclei with at least one *PTH1R* count. Six non-failing donors (27,728 nuclei) were compared with 60 donors with non-ischaemic cardiomyopathy (51 with dilated cardiomyopathy, eight with arrhythmogenic right ventricular cardiomyopathy and one with non-compaction cardiomyopathy; 169,558 nuclei) using a two-sided Mann–Whitney test on the donor percentages (Fig. 5F). To assess whether ambient RNA or sequencing depth could account for the difference, the same comparison was made for transcripts of fibroblasts (*DCN*), mural cells (*RGS5* and *NOTCH3*) and hepatocytes (*ALB*), and for the median library size of each donor’s cardiomyocyte nuclei (Supplementary Fig. 6A,B and Supplementary Methods 4).

### Multiome analysis

Transcriptomic, chromatin-accessibility and histone-modification profiles were obtained from the data deposit of Xie et al.^14^, a single-cell multiomic study of 36 adult non-failing and failing human hearts. We used three types of deposited objects, retaining the authors’ donor and cell-type annotations (12 cardiac cell types; Supplementary Methods 5).

For the transcriptomic analysis, we extracted counts for the same 13 genes from the Paired-Tag RNA object (131,297 nuclei with paired histone readouts; Supplementary Table 2A). A gene was considered detected in a nucleus if at least one count was present, and mean expression was calculated as the mean of log(1 + counts per 10,000) over all nuclei of a cell type. Detection in ventricular cardiomyocytes was also calculated for each of the 27 donors analysed by disease state (10 non-failing donors and 17 heart-failure donors with a recorded eGFR; 22,180 of 23,940 ventricular cardiomyocyte nuclei) (Fig. 1C,D). Pooled proportions are reported with 95% Wilson intervals.

For the chromatin accessibility analysis, we used the snATAC-seq peak-by-nucleus matrices (527,268 nuclei from 40 donors, 285,873 fixed 300-bp peaks). We extracted the 32 peaks within the *FGFR4* window (chr5:177,060,000–177,140,000; 11 peaks) and a window encompassing *PTH1R* (chr3:46,840,000–46,925,000; 21 peaks). Counts at each peak were divided by the sum of counts across all deposited peaks in the same nucleus and multiplied by 10,000. These normalised counts were averaged within cell types or donors. Nuclei with fewer than 500 total peak counts were excluded, and donor summaries were calculated for donors contributing at least 100 nuclei of the cell type. For each donor, the combined signal at the four peaks within E7 and E8 and, separately, the signal at the *FGFR4* promoter peak were divided by the total signal across all 32 peaks. The E7 and E8 fraction was then divided by its median in non-failing donors (15 donors in the snATAC-seq data). For donor-level E7 and E8 accessibility, 95% intervals were estimated from 2,000 bootstrap resamples of the nuclei within each donor (Supplementary Table 6C).

For histone modifications, we used the Paired-Tag objects for H3K27ac (67,462 nuclei) and H3K27me3 (62,138 nuclei). Counts in the deposited 15-kb bins were divided by the total number of fragments in each nucleus and multiplied by 10,000. We summed the signal in the two bins spanning each of *FGFR4* and *MYH7*, averaged it over the nuclei of each cell type in each donor, and compared ventricular cardiomyocytes with fibroblasts and with SMCs from the same individuals, requiring at least 30 nuclei of both cell types in a comparison (two-sided Wilcoxon signed-rank test). We calculated the median of the ratios between cell types within individual donors, using the same inclusion criterion (fibroblasts, 29 donors for H3K27ac and 30 for H3K27me3; SMCs, 20 and 18 donors; Supplementary Table 6D). *MYH7* served as a biological directional control for both histone marks. For the cell-type-resolved profiles across the locus, the normalised signal in each 15-kb bin was averaged over all nuclei of each cell type (Supplementary Fig. 3A,B).

Published DESeq2 results for heart-failure differential expression in ventricular cardiomyocytes were obtained from the study. The clinical metadata of the study recorded eGFR for 21 of 33 heart-failure patients, 17 of whom had nuclei in the dataset. These donors were grouped by eGFR (≥60, seven donors; 45–59, four; <45 ml/min/1.73 m², six), and non-failing donors served as a reference group. Differences in relative accessibility across the three heart-failure eGFR groups were assessed using the Kruskal–Wallis test (Supplementary Table 6A–C). For the analysis of ventricular geometry, LV mass index and relative wall thickness were recalculated from recorded LV end-diastolic diameter and wall thicknesses, using the Devereux formula and Mosteller body surface area. LVH and LV geometry were defined as for the clinical cohort. 15 of the 17 donors had wall-thickness measurements. *FGFR4* accessibility and histone signal in ventricular cardiomyocytes of the three donors with an eGFR below 60 ml/min/1.73 m² and LVH were compared with those of the other heart-failure donors with a recorded eGFR using two-sided Mann–Whitney tests; the histone comparison included donors with at least 30 ventricular cardiomyocyte nuclei (Supplementary Fig. 3C,D).

Cardiomyocyte *PTH1R* expression was examined in the same 27 donors as the percentage of each donor’s ventricular cardiomyocyte nuclei with at least one *PTH1R* count, with a 95% Wilson interval calculated from that donor’s nuclei. Heart-failure donors were divided at an eGFR of 60 ml/min/1.73 m²; non-failing donors, for whom eGFR was not recorded, served as a reference group. Groups were compared using two-sided Mann–Whitney tests on the donor percentages (Fig. 5G). The 15 heart-failure donors with echocardiographic wall measurements were further classified by the presence of an eGFR below 60 ml/min/1.73 m², LVH, both or neither (Supplementary Fig. 6C). The associations of the two factors with *PTH1R* detection were estimated jointly in a logistic model of the numbers of positive and negative nuclei per donor, with standard errors scaled by the square root of the Pearson dispersion (quasi-binomial) and inference based on the *t* distribution with the residual degrees of freedom. *FGFR1* was analysed in the same way as a control for differences in sequencing depth (Supplementary Fig. 6D and Supplementary Methods 5).

### Proteomic atlases

Cell-surface protein detection was taken from the CellSurfer surfaceome of primary adult human heart cells^18^, which records whether 1,144 cell-surface *N*-glycoproteins were identified in cardiomyocytes, cardiac fibroblasts, endothelial cells and SMCs (730, 818, 489 and 386 proteins, respectively). For the receptors, co-receptors and transporters of the CKD–MBD axis, a protein was scored as detected in a cell type if it was recorded as identified there; proteins absent from the published table were scored as not detected in any of the four cell types. Receptor tyrosine kinases (ERBB2, IGF1R, INSR and PDGFRB) and cell-type markers (LSMEM2 and PECAM1) were included for reference (Fig. 1F). Whole-cell protein abundance was taken from the cell-type-resolved Deep Visual Proteomics atlas^19^. Within each cell type, the abundance of each protein was expressed as its percentile rank among all proteins quantified in that cell type, and proteins without a quantified intensity were treated as not detected (Supplementary Fig. 1F).

### Mouse single-nucleus analysis

Cell Ranger filtered matrices (mm10) of left-ventricular nuclei from eight mice, four controls and four after chronic stress, were obtained from the deposit of Li et al.^20^. Nuclei were processed in Scanpy^46^. Each sample was filtered separately, removing nuclei more than five median absolute deviations (MADs) from the sample median in log total counts, log detected genes or the share of the 20 most abundant genes, nuclei with a mitochondrial share more than three MADs above the median or above 5%, and nuclei with fewer than 200 detected genes. Doublets were removed with Scrublet^47^ per sample. After normalisation to 10,000 counts and log transformation, 3,000 highly variable genes were selected (seurat_v3, batch-aware), and principal components were integrated across mice with Harmony^48^, followed by a k-nearest-neighbour graph on 30 components and Leiden clustering^49^ (resolution 0.6). Clusters were annotated by marker-gene scores (the original authors’ markers and standard lineage markers), and agreement with the authors’ labels was 99% for cardiomyocytes. Detection was computed on raw counts as the percentage of nuclei with at least one unique molecular identifier, per cell type and per mouse (mice with at least 50 nuclei of a type; 22,142 cardiomyocyte nuclei; Fig. 1G and Supplementary Fig. 1H). Detection of *Alb* and other markers of non-cardiomyocyte lineages in cardiomyocyte nuclei was used as a reference for low-level background RNA detection. Control and stress groups were compared with an exact two-sided Mann–Whitney test (four against four; *Fgfr4*, *P* = 0.11).

### Regulatory elements and their selection

Candidate regulatory elements at *FGFR4* (80-kb window, chr5:177,060,000–177,140,000, GRCh38) were defined from the ENCODE registry of candidate cis-regulatory elements^21^ and heart DNase peaks, giving 17 elements including the promoter. The initial screen used four criteria: (1) an enhancer-like cCRE class; (2) accessibility in adult left-ventricular DNase-seq in at least 5 of 24 ENCODE biosamples; (3) H3K4me1 signal of at least 1.0 in adult left ventricle (window median 0.16), an enhancer-associated histone modification; and (4) a link to *FGFR4* by scE2G^22^ in at least 4 of 89 fetal-heart cell types, or by ENCODE-rE2G^23^ in at least one heart biosample (Supplementary Methods 6). Among elements passing the initial screen, we applied a subsequent filter based on bulk histone tracks, requiring an H3K4me1/H3K27ac track-score ratio of at least 1. We retained elements with a cardiomyocyte-minus-fibroblast mean CpG methylation difference of at least 0.5 for follow-up (Supplementary Table 3).

### DNA methylation

Sorted-cell methylation (cardiomyocyte nuclei, heart fibroblasts, and smooth muscle) was taken from the Loyfer et al. atlas^25^. Individual donor subtracks were also inspected. The smooth-muscle track represents the atlas population and has no cardiac designation. ENCODE whole-genome bisulfite sequencing^21^ (human: pluripotent cells, mesoderm, embryonic heart, child and adult left ventricle and skeletal myoblasts; mouse: limb and heart from embryonic day 10.5 to 15.5 and adult heart^50^) was read from the bedMethyl files, discarding CpGs covered by fewer than three reads. Every methylome was checked against a gene-desert control (chr5:176,500,000–176,520,000), where mean CpG methylation was 0.85–0.93 in the nine human methylomes analysed. Methylation at each element was calculated as the mean methylation fraction across its CpGs.

### Chromatin and lineage tracks

ENCODE GRCh38 and mm10 signal tracks^21,51^ were read at 2,000 equal bins over each window. Lineage tracks were averaged over the replicate files of one experiment per biosample. The left-ventricle tracks of Fig. 2A were averaged over five experiments per assay (Supplementary Table 11). DNase is read-depth-normalised signal and ATAC-seq and ChIP-seq are −log10 signal *P* values. For each histone modification in the lineage figures, the signal scale was held constant across tracks, using the largest value across the displayed tracks. The accessions for the chromatin and methylation data are listed in Supplementary Table 11. To relate E8 (chr5:177,098,065–177,099,368; GRCh38) to previously characterised regulatory elements, we estimated the coordinates of the skeletal-muscle differentially methylated region from Sen et al.’s Fig. 6d^26^ (chr5:177,097,912–177,099,292; precision approximately ±50 bp). We placed Cao et al.’s FGFR4.E1 and FGFR4.E2 reporter-validated sites^27^ at chr5:177,098,983 and chr5:177,106,343, respectively, using their reported distances downstream of the transcript end and the current MANE transcript end (chr5:177,098,144; Supplementary Methods 7). Chromatin loops were taken from the loop calls of released ENCODE intact Hi-C experiments on human heart tissue; loops with both anchors within the 80-kb window were retained (57 calls from 28 experiments) and grouped by the positions of their anchors.

### Syntenic mouse intervals

Candidate intervals at the syntenic mouse *Fgfr4* locus were placed using alignment-derived mouse offsets from the mm10 *Fgfr4* start site (chr13:55,152,817). For E8, the offsets were +16,037 and +17,269 bp, yielding chr13:55,168,854–55,170,086 (0-based, end-exclusive). Independent UCSC hg38–mm10 chain alignment mapped 743 of 1,303 human E8 bases to the mouse locus. The chain-aligned mouse envelope was chr13:55,168,676–55,169,476. For the developmental comparison in Supplementary Fig. 2B,C, *Fgfr4* RNA expression was taken from the matched ENCODE poly(A) RNA-seq time course in the B6NCrl strain. Spearman correlation between *Fgfr4* expression and E8 methylation in the limb was calculated across the six matched embryonic stages (E10.5–E15.5), using values from independent RNA-seq and whole-genome bisulfite sequencing experiments. The accessions and values are given in Supplementary Table 5.

### Human developmental transcriptomics

We obtained GRCh38 gene-level RNA-seq quantifications from 15 released ENCODE experiments^21^ representing biosample populations comparable to those examined for DNA methylation (Fig. 3B,C): pluripotent H1 and H9 embryonic stem cells (four experiments), HUES64-derived mesodermal cells (two), embryonic and fetal heart tissue (three), adult left ventricular tissue (three), and skeletal myoblasts (three). Heart samples were restricted to embryonic and fetal biosamples for the developmental heart group. *FGFR4* expression is reported in transcripts per million (TPM), with one value per experiment and the median for each group. Expression values for POU5F1, MYOD1 and TNNT2 were examined to corroborate the biosample classifications. The expression and methylation datasets were obtained from independent experiments and were compared at the level of biosample population rather than individual samples.

### Fetal multiome atlas

Paired chromatin accessibility and gene expression in fetal human skeletal muscle and heart were obtained from the Human Development Multiomic Atlas^29^ (16 samples, 8 skeletal muscle and 8 heart, each treated as one donor; 212,796 cells in 22 muscle and 16 heart clusters), retaining the atlas’s cluster annotations. Cluster-level accessibility was obtained from the atlas’s ATAC signal tracks (−log_10_ signal *P* value). To compare clusters, each track was divided by the 99th percentile of its mean signal in 1-kb bins across the 2 Mb surrounding *FGFR4* (chr5:176,100,000–178,100,000), and accessibility at E8 was summarised as the maximum signal within the element on this scale. Cluster-level *FGFR4* expression was calculated as pseudobulk counts per million (the sum of *FGFR4* counts divided by the sum of all counts over the cells of a cluster). Clusters in which a single donor contributed at least 90% of the cells were excluded, leaving 28 clusters (150,234 cells). For display, tracks were averaged across the clusters of each cell group (Fig. 3D). For the donor-level analysis, the fragments of each sample were assigned to clusters by cell barcode, and E8 accessibility was calculated for each cluster in each donor as the number of fragments overlapping E8 per 1,000 fragments in the same 2-Mb window, alongside *FGFR4* counts per million in the same cells. After exclusion of the single-donor clusters and of combinations of cluster and donor with fewer than 100 cells or fewer than 1,000 fragments in the window, 118 combinations from 15 donors remained. Spearman correlations were calculated across clusters and, separately, within each donor contributing at least five clusters (14 donors). The within-donor coefficients were compared with zero using a two-sided Wilcoxon signed-rank test (Fig. 3E and Supplementary Methods 10).

### Clinical study population and design

Adults aged ≥18 years with non-dialysis CKD and an eGFR of 15–90 ml/min/1.73 m² at screening were enrolled at Vinmec Times City International Hospital, Hanoi, Vietnam, between 2023 and 2026, with follow-up during this period. To examine ventricular structure before overt cardiac remodelling, the exclusion criteria comprised clinically recognised LVH, a documented diagnosis of hypertension at screening, previous myocardial infarction, heart failure, coronary artery disease, cardiomyopathy, significant valvular disease, and kidney replacement therapy. Prevalent LVH was adjudicated from the reporting clinician’s interpretation of the screening echocardiogram; the quantitative definition in the **Echocardiography** section was applied only in analysis. Medications in use were recorded at the baseline visit.

Participants attended five visits over 24 months, with blood sampling and biochemical measurements at each visit and echocardiography at baseline, 12, and 24 months. Participant counts and follow-up are summarised in Fig. 5A. The 200 enrolled participants attended 865 study visits, at which 524 echocardiograms were obtained before quality control. The study was approved by the Institutional Review Board of Vinmec Times City International Hospital, Hanoi (08/2023/CN-HDDD VMEC, granted on 27 February 2023) and conducted in accordance with the Declaration of Helsinki. All participants gave written informed consent. Details of screening and study visits are given in Supplementary Methods 1 and Supplementary Table 7A–C.

### Echocardiography

All echocardiography was performed by a single operator at the hospital’s Cardiovascular Centre using a Vivid S70N system (GE HealthCare). Septal and posterior wall thickness and LV internal dimensions were measured at end-diastole and end-systole from two-dimensionally guided M-mode recordings according to chamber-quantification recommendations^11^. LV mass (Devereux formula^12^), calculated from the end-diastolic dimensions, was indexed to body surface area (Du Bois formula^52^). LVH was defined as LV mass index >115 g/m² in men or >95 g/m² in women. LV geometry was classified from LV mass index and relative wall thickness (RWT), with RWT above 0.42 defining concentric geometry. Manual quality controls were performed to ensure accuracy of echocardiograms.

Diastolic assessment consisted of mitral E and A velocities, septal and lateral e′, averaged E/e′, and left atrial volume index^53^. One of 524 echocardiograms had internally inconsistent wall measurements and was excluded, leaving 523. Details regarding echocardiogram analyses and quality control are given in Supplementary Methods 2.

### Biochemical measurements

At each visit, creatinine, calcium, ionised calcium, phosphate, and albumin were measured in fresh samples using an AU5800 analyser (Beckman Coulter). eGFR was calculated using the Chronic Kidney Disease Epidemiology Collaboration (CKD-EPI) 2021 creatinine equation using age at each study visit and without adjustment for race^54^. Intact PTH was measured in fresh samples by chemiluminescent microparticle immunoassay (Architect i2000, Abbott; reference interval 15.00–68.30 pg/ml).

Plasma FGF23 was measured in duplicate using an enzyme-linked immunosorbent assay (Human FGF23 DuoSet, DY2604-05; R&D Systems; calibrated range 78.1–5,000 pg/ml). Samples reading below the lowest calibrator were re-assayed at doubled volume, halving the effective lower limit to 39 pg/ml (20 pg/ml in the earliest batches; Supplementary Methods 3). Values below the limit were analysed at their extrapolated concentrations. The associations of FGF23 with eGFR, phosphate and PTH across all visits were measured using Spearman correlations. We also regressed log_10_ FGF23 on eGFR, including study visit and assay batch as fixed effects and clustering standard errors by participant. Assay methods are detailed in Supplementary Methods 3.

### Statistics for the genomic analyses

Group comparisons used two-sided non-parametric tests as stated with each analysis; proportions are given with 95% Wilson intervals. The published DESeq2 comparisons are reported with their adjusted *P* values. Other genomic tests use nominal two-sided *P* values.

### Statistical analysis of the clinical cohort

Linear regression models treated each echocardiogram as an observation and were adjusted for age, sex, body mass index, systolic and diastolic blood pressure, heart rate, and eGFR. Because participants contributed up to three echocardiograms, standard errors were clustered by participant. The primary FGF23 model is reported in Supplementary Table 8B. FGF23 and PTH were log_10_-transformed, with estimates per tenfold higher concentration, and exposures were standardised to 1 SD for comparisons among markers. The associations were also analysed separately at each visit, decomposed into within- and between-participant components, and, for PTH, reduced to one observation per participant (Supplementary Methods 8). Modification of the PTH association by kidney function was examined by adding a product term between log_10_ PTH and eGFR. The shape of the PTH–LV mass association was modelled using restricted cubic splines with five knots, and non-linearity was tested by joint Wald test (Supplementary Methods 8, Supplementary Fig. 5E and Supplementary Table 10C). For direct comparison, standardised PTH and FGF23 concentrations were used in the same model and the difference between their coefficients estimated, with cluster-bootstrap 95% CIs (2,000 participant-level resamples). PTH, phosphate, calcium and albumin were analysed in relation to LV mass index and each cardiac dimension on a common standardised scale. We also fitted models containing both PTH and phosphate to assess their mutually adjusted associations with ventricular dimensions (Supplementary Table 9A–D).

For the diastolic analyses, the primary outcome was averaged E/e′, with septal e′, lateral e′, left atrial volume index and E/A as secondary outcomes (Supplementary Methods 9, Supplementary Fig. 5F and Supplementary Table 10B). Further sensitivity analyses (batch effect and quantification limits; alternative handling of repeated measurements; restriction to observations without LVH or with normal geometry) are detailed in Supplementary Methods 3 and 8, Supplementary Fig. 5 and Supplementary Tables 8B, 9 and 10. To assess the potential attenuation of FGF23 associations due to measurement error, we estimated the reliability of individual FGF23 measurements using a one-way random-effects intraclass correlation coefficient (ICC) for covariate-adjusted log_10_ FGF23 concentrations. The FGF23 coefficient was divided by this reliability. The same correction was applied to PTH for comparison on the standardised scale, with 95% CIs from 2,000 participant-level cluster-bootstrap resamples (Supplementary Methods 3). Analyses used Python version 3.13 (NumPy, SciPy, pandas, statsmodels, Matplotlib) with fixed random seeds.

Continuous variables are presented as mean ± SD or median (interquartile range), and categorical variables as number (percentage). Apart from the specified transformations, standardisation and quality-control procedures, no further data transformations or exclusions were applied. Models included all observations with complete data for their variables, without imputation; the numbers of observations and participants are reported with each analysis. *P* values are two-sided, with *P* < 0.05 considered statistically significant. *P* values for clinical analyses were not adjusted for multiple comparisons. The association of FGF23 with LV mass index was the prespecified primary analysis.

## Data availability

Participant-level clinical data are not publicly available, under the terms of the ethics approval and participant consent. The pseudonymised analysis dataset is available from the corresponding author on reasonable request, subject to approval by the Institutional Review Board of Vinmec Times City International Hospital and a data use agreement. Source data are provided with this paper.

All other data analysed here are public. The integrated cardiac single-nucleus atlas is available from the Single Cell Portal under accession SCP3689. The multiomic study of 36 human hearts is available from Zenodo under record 15232790. The mouse left-ventricular single-nucleus matrices are available from figshare under accessions 28784090 and 28847951. Chromatin, DNase, whole-genome bisulfite and RNA-seq data are available from the ENCODE portal; the signal-track, methylome, Hi-C and RNA-seq accessions are listed in Supplementary Table 11. Human developmental RNA-seq gene quantifications used for Fig. 3C are available under file accessions ENCFF667AIY, ENCFF216CFE, ENCFF395XDK, ENCFF910OBU, ENCFF749RUQ, ENCFF553EAV, ENCFF803YED, ENCFF496OSH, ENCFF089NNQ, ENCFF269SPH, ENCFF092YVT, ENCFF789UOH, ENCFF354AZS, ENCFF247SWB and ENCFF803CZZ. The sorted-cell methylation atlas is available through the UCSC Genome Browser, and single-cell expression through the CZ CELLxGENE Census (version 2025-11-08). The Human Development Multiomic Atlas is available from Zenodo under records 15014659, 15014535 and 17427146. The CellSurfer surfaceome is available from its publication^18^, and the cell-type-resolved proteome was obtained from the Human Protein Atlas (https://www.proteinatlas.org). Candidate cis-regulatory elements and enhancer–gene links were obtained from the ENCODE registry and the scE2G and ENCODE-rE2G publications.

## Code availability

The analysis code and scripts used to prepare the figures accompany the submission. The project repository is https://github.com/loganminhdang/fgf23-pth-ckd-heart.

## Acknowledgements

The authors thank the study participants and the staff of the Cardiovascular Centre and clinical laboratory of Vinmec Times City International Hospital. This study used data generated by the ENCODE Consortium, the CZ CELLxGENE Census, the Human Development Multiomic Atlas, the Human Protein Atlas and the CellSurfer resource, and the authors thank the consortia and investigators who made them available.

## Funding

VinUniversity supported this work (VUNI.2122.SG09). The funder had no role in study design, data collection, analysis, interpretation or the decision to submit for publication.

## Author contributions

Q.M.D. conceived and designed the multiomic investigation, curated and verified the clinical dataset, including quality control of the echocardiographic measurements and quantification of blood analytes, performed the statistical, single-nucleus and epigenomic analyses, prepared the figures, and wrote the manuscript. T.T.N. conceived and designed the clinical study, obtained funding, and supervised the work. N.T.N., H.N.T.N., K.T.T., T.H.T.T., T.D.N., R.M.A.P. and T.N.T. contributed to participant recruitment, clinical and echocardiographic assessment, data collection, and laboratory measurements. H.X.N., K.S.P. and M.T. contributed to clinical study design and interpretation. All authors critically revised the manuscript.

## Competing interests

The authors declare no competing interests.

## Declaration of generative AI use

During the preparation of this work the authors used Claude (Anthropic) and ChatGPT (OpenAI) to assist with checking code used for verifying consistency and plausibility of clinical measurements, checking the analysis code, and language editing. The authors reviewed and edited the output and take full responsibility for the content of the publication.

## Notes

### Competing Interest Statement

The authors have declared no competing interest.

### Author Declarations

Ethics committee/IRB of Vinmec Times City International Hospital gave ethical approval for this work.

### Summary of Updates

This version updates the manuscript's title, abstract, figure presentation, and supplementary information.

