## Supplementary methods, Figures, and Tables for "Epigenomic restriction of FGFR4 in human heart muscle"


#### Contents


Supplementary Methods 1–10

Supplementary Figures 1–6

Supplementary Tables 1 and 7–10 (this document); Supplementary Tables 2–6 and 11 (Supplementary_Tables_2-6_and_11.xlsx)

Supplementary References

### Supplementary Methods

#### Supplementary Methods 1. Cohort screening, enrolment and definitions

Eligibility was assessed by a physician at screening, before enrolment, on the most recent clinical eGFR measurement. Attendance at visits 1–5 was 200, 179, 169, 162, and 155 of the 200 participants. Of the 14 patients excluded at screening, nine had documented hypertension. Hypertension onset predated the diagnosis of CKD in one, was concurrent with or followed it in six, and was not recorded in two. One patient additionally had previous myocardial infarction or ischaemic heart disease, and two had left ventricular hypertrophy (LVH) reported on the screening echocardiogram. Five had an eGFR outside the eligibility range, two above 90 and three below 15 ml/min/1.73 $m^2$. Some patients met more than one criterion (Supplementary Table 7A). Four participants started kidney replacement therapy during follow-up (two kidney transplants and two instances of dialysis), which all took place after the participants’ last study visit.

Echocardiography was used to judge participant eligibility and baseline assessment. Prevalent LVH was adjudicated from the reporting clinician’s interpretation rather than from calculated LV mass index. 11 of the 199 participants met the quantitative LVH definition, nine within 20% of the applicable sex-specific threshold and five within 10% (Supplementary Table 7B). They were retained in the primary analysis, with analyses excluding observations meeting LVH criteria reported in Supplementary Fig. 5D and Supplementary Tables 9B and 10A.

#### Supplementary Methods 2. Echocardiographic quality control and analyses

LV mass was calculated from the linear dimensions as:

where LVIDd is the LV internal diameter in diastole, IVSd the interventricular septal thickness in diastole, and PWTd the posterior wall thickness in diastole[S1,S2], and indexed to body surface area by the Du Bois formula[S3]. Prespecified plausible ranges were 5–20 mm in diastole and 6–25 mm in systole for septal thickness, and 30–60 mm in diastole and 15–45 mm in systole for LV internal dimension. One of 524 echocardiograms, whose report gave internally inconsistent septal and posterior wall measurements, was excluded. LV geometry was classified as normal geometry, concentric remodelling, eccentric hypertrophy, or concentric hypertrophy according to LV mass index and relative wall thickness (RWT).

Posterior wall thickness in diastole was derived from the reported RWT and LVIDd as:

; RWT was then recalculated as .

Echocardiographic values were checked for internal consistency (plausible ranges; systolic below diastolic LV internal diameter; fractional shortening 15–50%; systolic above diastolic septal thickness; posterior-to-septal wall ratio; RWT 0.2–0.7; LV mass index 35–200 $g/m^2$; E/A and $E/e'$ arithmetic; and ranges for $e'$, E, A, tricuspid regurgitation velocity, left atrial volume index and global longitudinal strain).

The E/A ratio was computed from the E- and A-wave velocities.

#### Supplementary Methods 3. FGF23 quantification

Samples were assayed in duplicate and re-assayed if replicate error exceeded 10%. Samples above the calibrated range were diluted and re-assayed, whereas low-concentration samples were re-assayed at doubled volume when required.

An internal quality control sample was included across runs to monitor assay performance, control run-to-run variation, and minimise batch effects. Runs were accepted only when FGF23 internal quality control values fell within prespecified control limits; failed runs were rejected and re-assayed.

Quantification limits depended on sample volume and assay batch: 78 pg/ml at standard volume, 39 pg/ml at doubled volume, and 20 pg/ml in the earliest batches. Each sample’s applicable limit is recorded in the analysis dataset. Measurements below the limit of quantification were retained using values extrapolated from the standard curve and corrected for dilution, with sensitivity analyses excluding these values reported in Supplementary Table 8B.

Because nine of the 15 batches contained samples from multiple study visits (Supplementary Fig. 5A), we also evaluated potential batch effects in a sensitivity analysis by adding assay batch as a fixed effect to the primary FGF23 model (Fig. 5B; Supplementary Table 8B).

**Assay validity.** We examined the relation of measured FGF23 to eGFR, phosphate and PTH across all 865 visits of the 200 participants, including values below the limit of quantification at their extrapolated concentrations. Spearman correlations were computed overall and at each visit; median FGF23 was summarised by category of eGFR; and $\log_{10}$FGF23 was regressed on eGFR with study visit, and with study visit and assay batch, as fixed effects and standard errors clustered by participant (Supplementary Table 8A).

**Measurement error.** Random variation in single FGF23 measurements could attenuate the FGF23–LV mass association. The reliability of individual FGF23 measurements was estimated as the one-way random-effects intraclass correlation (method of moments, unbalanced groups) of $\log_{10}$FGF23 across all 865 visits after removal of the effects of the primary model covariates (age, sex, body-mass index, systolic and diastolic blood pressure, heart rate and eGFR). The FGF23 coefficient from the primary model was divided by the reliability. 95% CIs were obtained from 2,000 participant-level cluster-bootstrap resamples, in which the reliability and the coefficient were re-estimated. For comparison on the standardised scale, the same correction was applied to PTH. Estimates are given in Supplementary Table 8B.

#### Supplementary Methods 4. Expression of CKD–MBD genes in human cardiac single-cell data

Transcript detection was quantified as the percentage of nuclei with non-zero expression, using the atlas’s harmonised cell-type annotations[S4]. Detection rates were stratified by constituent study, library chemistry, anatomical region and disease state (Supplementary Fig. 1A–E). To avoid confounding of disease state by study-level batch effects, the comparison of non-failing, hypertrophic and dilated cardiomyopathy hearts was restricted to a single study with a uniform tissue-processing and sequencing workflow[S5]. Studies that used more than one library chemistry were reported separately by chemistry, giving within-study comparisons in which tissue procurement and processing were held constant.

PTH1R, which encodes the parathyroid hormone 1 receptor, was summarised in the same way as a comparator for the receptor of the other hormone examined in the cohort. To examine whether pooled estimates concealed individual hearts with higher detection, detection in ventricular cardiomyocytes was also calculated separately for each donor who contributed at least 100 ventricular cardiomyocyte nuclei (202 donors; 724,615 of the 724,971 nuclei; median 2,725 nuclei per donor). Results are given in Supplementary Table 1A–C. Both analyses used the transcript counts and annotations of the published atlas without modification.

**Cardiac conditions in CZ CELLxGENE Census.** Cells were taken from the CZ CELLxGENE Census[S6] (release 2025-11-08) with tissue_general ‘heart’ and is_primary_data true. Disease terms represented by at least 800 cells were retained (13 terms; 2,936,207 cells with a resolved cell class), of which 11 included cardiomyocytes (2,884,607 cells) and are shown. Cell classes were assigned from the Census cell-type label: cardiomyocytes (labels containing ‘cardiac muscle’, ‘cardiomyocyte’ or ‘cardiac myocyte’), fibroblasts (‘fibroblast’) and mural cells (‘pericyte’, ‘smooth muscle’ or ‘mural’); these three classes comprised 1,864,370 cells in the 11 conditions. Detection is the percentage of cells with a count above zero.

**PTH1R in cardiomyopathy.** The comparison was made within a single dataset that includes patients with dilated, arrhythmogenic right ventricular or non-compaction cardiomyopathy as well as non-failing donors, so that condition was not confounded with study[S7]. Cardiomyocytes were defined as above, and donors with fewer than 50 cardiomyocyte nuclei were excluded, leaving six non-failing donors (27,728 nuclei) and 60 donors with cardiomyopathy (169,558 nuclei). The median percentage of nuclei with a PTH1R count was 0.90% in non-failing donors and 2.63% in cardiomyopathy (two-sided Mann–Whitney $P = 0.0017$). To judge whether ambient RNA could account for this difference, transcripts of other cell types were counted in the same cardiomyocyte nuclei: DCN (fibroblasts; medians 23.6% and 12.8%, $P = 0.021$), RGS5 (mural cells; 5.3% and 6.2%, $P = 0.10$), NOTCH3 (mural cells; 0.90% and 0.81%, $P = 0.32$) and ALB (hepatocytes; 0.015% and 0.023%, $P = 0.82$). Library size was summarised for each donor as the median total count per cardiomyocyte nucleus.

#### Supplementary Methods 5. Multiome data analysis

Accessibility was taken from the two deposited snATAC objects (FNIH and CAREHF cohorts), transcripts from the Paired-Tag RNA object (read with the R package qs) and histone marks from the H3K27ac and H3K27me3 Paired-Tag objects. Nucleus metadata (donor and cell type) came from the study’s Table S6. Per-nucleus normalisation before averaging was used because cardiomyocyte nuclei in this deposit contain about twice the fragments of fibroblast nuclei. At 15-kb resolution, E7 and E8 fall into one bin with the FGFR4 gene body, so histone panels resolve the locus rather than individual elements. Per-donor accessibility intervals are 95% intervals from 2,000 bootstrap resamples of each donor’s own nuclei. LV mass was calculated as $0.8 \times 1.04 \times ((LVEDD + IVS + PWT)^3 - LVEDD^3) + 0.6$ g and indexed to Mosteller body surface area.

**PTH1R expression by kidney function and LVH.** Pooled PTH1R detection in ventricular cardiomyocytes was 0.20% in non-failing donors (28 of 14,072 nuclei; 10 donors), 0.65% in heart-failure donors with an eGFR of at least 60 ml/min/1.73 $m^2$ (28 of 4,296; seven donors) and 1.57% in those with an eGFR below 60 (60 of 3,812; 10 donors). Among the 15 heart-failure donors with wall measurements, pooled detection was 0.61% with neither an eGFR below 60 nor LVH (20 of 3,300 nuclei; five donors), 0.80% with LVH only (8 of 996; two donors), 0.96% with an eGFR below 60 only (23 of 2,387; five donors) and 2.64% with both (20 of 758; three donors). The joint association was estimated in a binomial generalised linear model (logit link) of the numbers of positive and negative nuclei per donor, with indicator terms for eGFR below 60 and for LVH. Standard errors were multiplied by the square root of the Pearson dispersion (1.70; not allowed below 1), and tests and 95% confidence intervals used the t distribution with the residual degrees of freedom (12). The odds ratios were 2.10 (95% CI, 1.05–4.20; $P = 0.038$) for eGFR below 60 and 2.11 (1.05–4.23; $P = 0.037$) for LVH; with eGFR below 60 as the only term in all 17 donors, the odds ratio was 2.44 (1.20–4.97; $P = 0.018$). When sequencing depth ($\log_2$ of the donor’s median

UMI count per nucleus relative to the median of the heart-failure donors) was added to the joint model, the odds ratios were 2.70 (1.02–7.13; $P = 0.046$) for eGFR below 60 and 1.99 (0.95–4.16; $P = 0.065$) for LVH. For FGFR1, analysed in the same nuclei as a control, the corresponding odds ratios in the joint model were 1.33 (0.96–1.83; $P = 0.083$) and 0.73 (0.50–1.08; $P = 0.10$). These comparisons are between donors at a single time point; each heart-failure donor’s estimate rests on 1–14 positive nuclei (Fig. 5G and Supplementary Fig. 6C,D).

#### Supplementary Methods 6. Element-to-gene assignment

We used the scE2G[S8] fetal-heart map (89 cell types) and ENCODE-rE2G[S9] as enhancer–gene predictors for screening enhancers (Methods and Supplementary Table 3). An element was considered linked to FGFR4 if scE2G predicted the link in at least 4 of the 89 cell types or if ENCODE-rE2G predicted it in at least one heart biosample. In Fig. 2A, an arc joins the FGFR4 transcription start site to each element with an ENCODE-rE2G link in at least one heart biosample, with line weight increasing with the number of biosamples supporting the link.

#### Supplementary Methods 7. Published validation coordinates

Skeletal-muscle-tissue hypomethylated regions over X5 (chr5:177,088,222–177,089,369) and E8 (chr5:177,097,912–177,099,292) were taken from Sen et al.[S10] The FGFR4 enhancers of Cao et al.[S11] (FGFR4.E1 and FGFR4.E2, 839 bp and 8,199 bp downstream of the transcript end) were placed against the MANE transcript end (chr5:177,098,144), placing FGFR4.E1 at chr5:177,098,983, inside E8. Features narrower than 320 bp are drawn at 320 bp.

#### Supplementary Methods 8. LV mass models and robustness analyses

**Primary model**. Each echocardiogram was analysed as one observation:

$$\mathrm{LVMI}_{ij} = \beta_0 + \beta_1 \log_{10}\mathrm{FGF23}_{ij} + \gamma^{T}X_{ij} + \varepsilon_{ij}$$

for echocardiogram $j$ in participant $i$, where $X_{ij}$ contains age, sex, body-mass index, systolic and diastolic blood pressure, heart rate and eGFR recorded at the same visit. $\beta_1$ is the difference in LV mass index per 10-fold higher FGF23. Because participants contributed up to three echocardiograms, the variance of each coefficient was estimated with the cluster-robust sandwich estimator, with participants as clusters (CR1 small-sample correction; normal-based confidence intervals and *P* values). PTH models replace $\log_{10}$FGF23 with $\log_{10}$PTH, and anatomical models replace LV mass index with the corresponding cardiac dimension measure. Where a covariate was itself the exposure, as eGFR was in the comparison of markers, it was omitted from its own adjustment set. Age at each visit was calculated from the date of birth, and body-mass index from measured weight and height.

**Shape of the PTH association**. The PTH–LV mass association was modelled with a restricted cubic spline in $\log_{10}$PTH, with five knots at the 5th, 27.5th, 50th, 72.5th and 95th percentiles of the PTH distribution in the normal-geometry subset (33.1, 59.1, 83.2, 122.6 and 253.6 pg/ml). The knots were defined once and retained across analyses, so that curves from the full and normal-geometry samples are directly comparable. Nonlinearity was assessed by a joint Wald test of the nonlinear spline terms.

**Kidney function and PTH concentration**. The coefficient of eGFR was estimated with and without $\log_{10}$PTH in the model. A product term between $\log_{10}$PTH and eGFR was then added, and the PTH association was estimated at eGFR 60, 45, 30 and 15 ml/min/1.73 $m^2$ by refitting the model with eGFR centred at each value (Supplementary Table 10A). PTH was also expressed relative to the upper limit of the assay’s reference interval (68.3 pg/ml), in four groups (Supplementary Table 10C).

**Repeated measurements**. The PTH association was also estimated separately at visits 1, 3 and 5, and at patient level, with LV mass index, $\log_{10}$PTH and covariates averaged across each participant’s echocardiograms. It was further decomposed into between- and within-participant components:

$$\text{LVMI}_{ij} = \beta_0 + \beta\_B\, \bar{x}_i + \beta\_W\, (x_{ij} - \bar{x}_i) + \gamma^T X_{ij} + \varepsilon_{ij}$$

where $x_{ij}$ is $\log_{10}$PTH at echocardiogram *j* and $\bar{x}_i$ is that participant’s mean. $\beta\_B$ compares participants with persistently different PTH; $\beta\_W$ compares visits within the same participant and is therefore unaffected by stable differences between people.

**Robustness**. The PTH association was re-estimated with the covariate set prespecified for the diastolic analyses (age, sex, body-mass index, systolic blood pressure and eGFR; Supplementary Methods 9); with additional adjustment for weight and albumin, as indirect correlates of volume status, together with calcium; with additional adjustment for FGF23, phosphate and calcium, to assess independence from the other mineral-metabolism markers; with LV mass indexed to $\text{height}^{2.7}$ rather than body surface area; and restricted to observations without LVH and to observations with normal LV geometry. Complete estimates are given in Supplementary Fig. 5D and Supplementary Table 10A.

#### Supplementary Methods 9. Diastolic analyses

Diastolic indices were available at the baseline echocardiogram only and were analysed in participants with normal LV geometry, one observation per participant. The primary outcome was the average E/e′ ratio; secondary outcomes were septal and lateral mitral annular e′

velocities, left atrial volume index and the mitral inflow E/A ratio, recalculated from the peak E and A velocities. To allow comparison across indices, each outcome was expressed as a z-score, and associations are reported per 10-fold higher PTH or FGF23. Models were fitted with the primary covariates and with a prespecified set (age, sex, body-mass index, systolic blood pressure and eGFR). As a positive control for measurement validity, the expected associations of age with E/e′ and with septal and lateral e′ were estimated in native units per year. Results are given in Supplementary Fig. 5F and Supplementary Table 10B.

#### Supplementary Methods 10. Fetal multiome atlas

**Sources.** Per-cluster ATAC signal tracks ($-\log_{10}$ signal P value) of the 22 skeletal-muscle and 16 heart clusters were obtained from the Human Development Multiomic Atlas[S12]. Per-sample gene-count matrices and fragment files were obtained from Zenodo records 15014659 (fetal skeletal muscle) and 15014535 (fetal heart), and the assignment of cell barcodes to clusters from record 17427146. There were 16 samples (eight of each tissue), each treated as one donor, and 212,796 cells in the 38 clusters. Elements were E7 (chr5:177,094,178–177,095,382), E8 (chr5:177,098,065–177,099,368), E9 (chr5:177,100,625–177,101,284) and E16 (chr5:177,116,211–177,117,879), with the promoter interval chr5:177,085,915–177,087,915 (GRCh38).

**Cluster-level accessibility and expression.** For each cluster, the signal track was summarised as the mean in 2,000 1-kb bins across chr5:176,100,000–178,100,000, and the 99th percentile of these bins was used as the scale for that cluster. E8 accessibility is the maximum signal within E8 divided by this value. FGFR4 expression is the sum of FGFR4 counts divided by the sum of all counts over the cells of the cluster, expressed per million. Ten clusters in which the largest sample contributed at least 90% of the cells were excluded, leaving 28 clusters (16 of skeletal muscle and 12 of heart; 150,234 cells). For Fig. 3D, the signal in 25-bp bins across chr5:177,070,000–177,125,000 was divided by the cluster’s scale and averaged, without weighting, over the clusters of each group: myogenic progenitors (three clusters), myoblasts and myocytes (six), cardiomyocytes (four), fibroblasts (three) and smooth muscle cells and pericytes (two). Groups were assigned from the atlas’s cluster names. In Fig. 3E, PAX7-positive myoblasts are represented by one cluster and myocytes by five.

**Donor-level analysis.** Fragments overlapping chr5:176,100,000–178,100,000 were obtained from each sample’s fragment file and assigned to clusters by cell barcode. For each cluster in each sample, E8 accessibility was the number of fragments overlapping E8 per 1,000 fragments in the window, and FGFR4 expression was the number of FGFR4 counts per million counts in the same cells. Of 249 combinations of cluster and sample, 118 from 15 donors remained after exclusion of the single-donor clusters and of combinations with fewer than 100 cells or fewer than 1,000 fragments in the window. The Spearman correlation between the two quantities was calculated within each of the 14 donors with at least five clusters (median 0.53; range −0.13 to 0.88; positive in 13), and the 14 coefficients were compared with zero using a two-sided Wilcoxon signed-rank test ($P = 6 \times 10^{-4}$). Across the 28 clusters, the Spearman correlation between E8 accessibility and FGFR4 expression was 0.93 ($P = 3 \times 10^{-13}$; 0.86 across all 38 clusters).

### Supplementary Figures

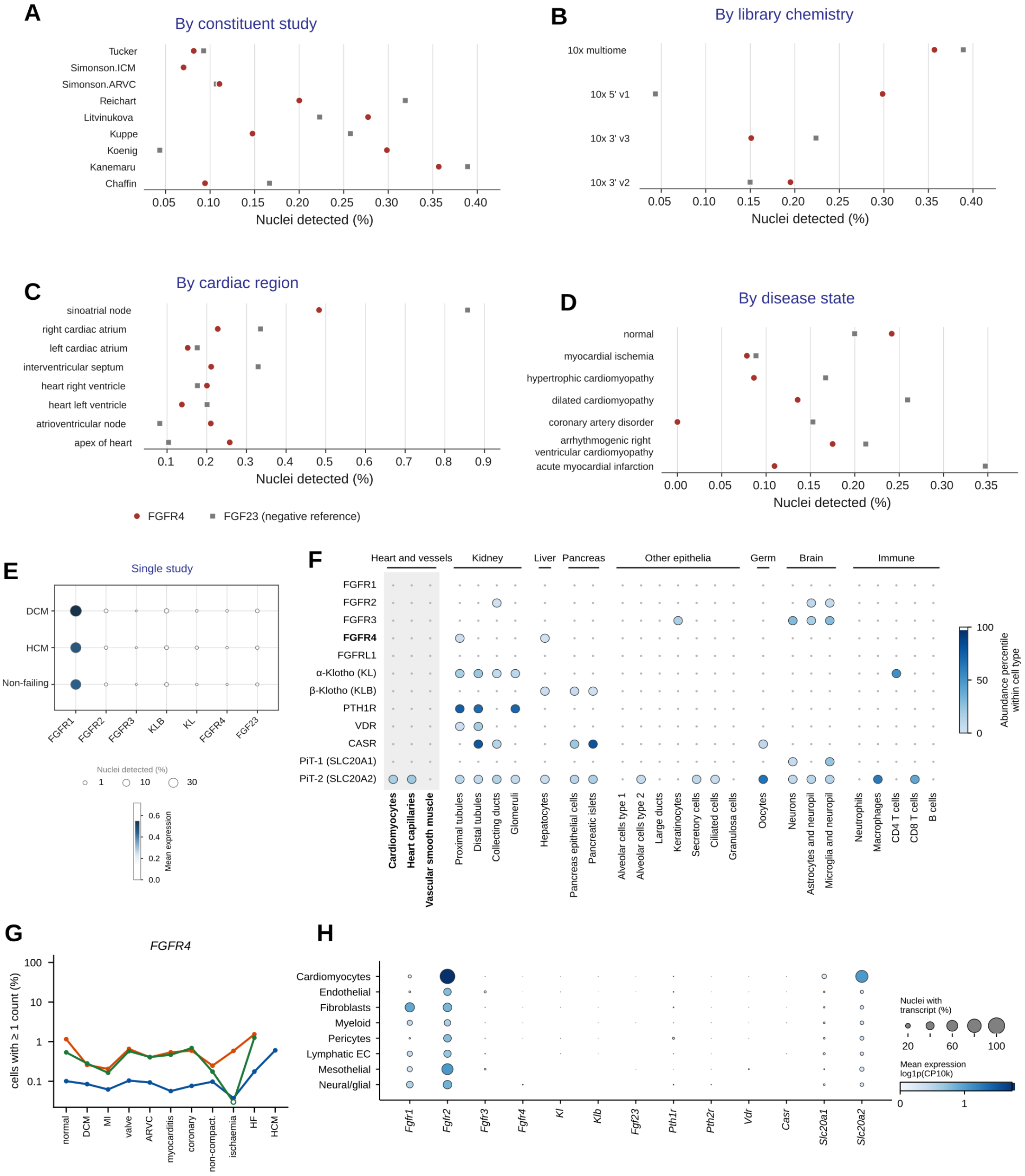


**Supplementary Fig. 1. FGFR4 detection across studies, library chemistries, cardiac regions, disease states and species, and abundance of CKD–MBD proteins across human cell types.** **A**–**D**, Detection of FGFR4 across the integrated single-nucleus atlas (2,479,674 nuclei, 209 individuals), stratified by constituent study (**A**), library chemistry (**B**), anatomical region (**C**) and disease state (**D**), with FGF23, a predominantly bone-derived hormone, shown as a negative reference. **E**, FGF-receptor, Klotho-family and FGF23 transcripts in ventricular cardiomyocytes from non-failing, hypertrophic cardiomyopathy and dilated cardiomyopathy hearts of a single constituent study processed with one pipeline and library chemistry (FGFR4: 0.042%, 0.094% and 0.094% of nuclei; Supplementary Table 1C). Dot area denotes the percentage of nuclei with detectable transcript and colour denotes mean expression. **F**, Receptors, co-receptors and transporters of the CKD–MBD axis in a cell-type-resolved proteomic atlas of human cell types (Deep Visual Proteomics; 26 cell types). Colour denotes the percentile rank of the protein among the proteins quantified in that cell type; small grey dots denote proteins that were not quantified. Cardiac cell types are shaded. FGFR4 was quantified only in hepatocytes and proximal tubule cells. **G**, Percentage of cells with at least one count of FGFR4 in cardiomyocytes, fibroblasts and mural cells (pericytes and smooth muscle cells) among primary human heart cells in CZ CELLxGENE Census, for the 11 conditions that include cardiomyocytes, ordered by descending cardiomyocyte count. **H**, Transcripts of the 13 CKD–MBD genes across the cell types of the mouse left ventricle (four control and four chronically stressed mice; Li et al.). Dot area denotes the percentage of nuclei with the transcript and colour denotes mean log-normalised expression. In **E**–**H**, cells without a resolved cell-type annotation were excluded. ARVC, arrhythmogenic right ventricular cardiomyopathy; CKD–MBD, chronic kidney disease–mineral and bone disorder; CP10k, counts per 10,000; DCM, dilated cardiomyopathy; EC, endothelial cell; FGFR, fibroblast growth factor receptor; HCM, hypertrophic cardiomyopathy; HF, heart failure; KL, α-Klotho; KLB, β-Klotho; MI, myocardial infarction.

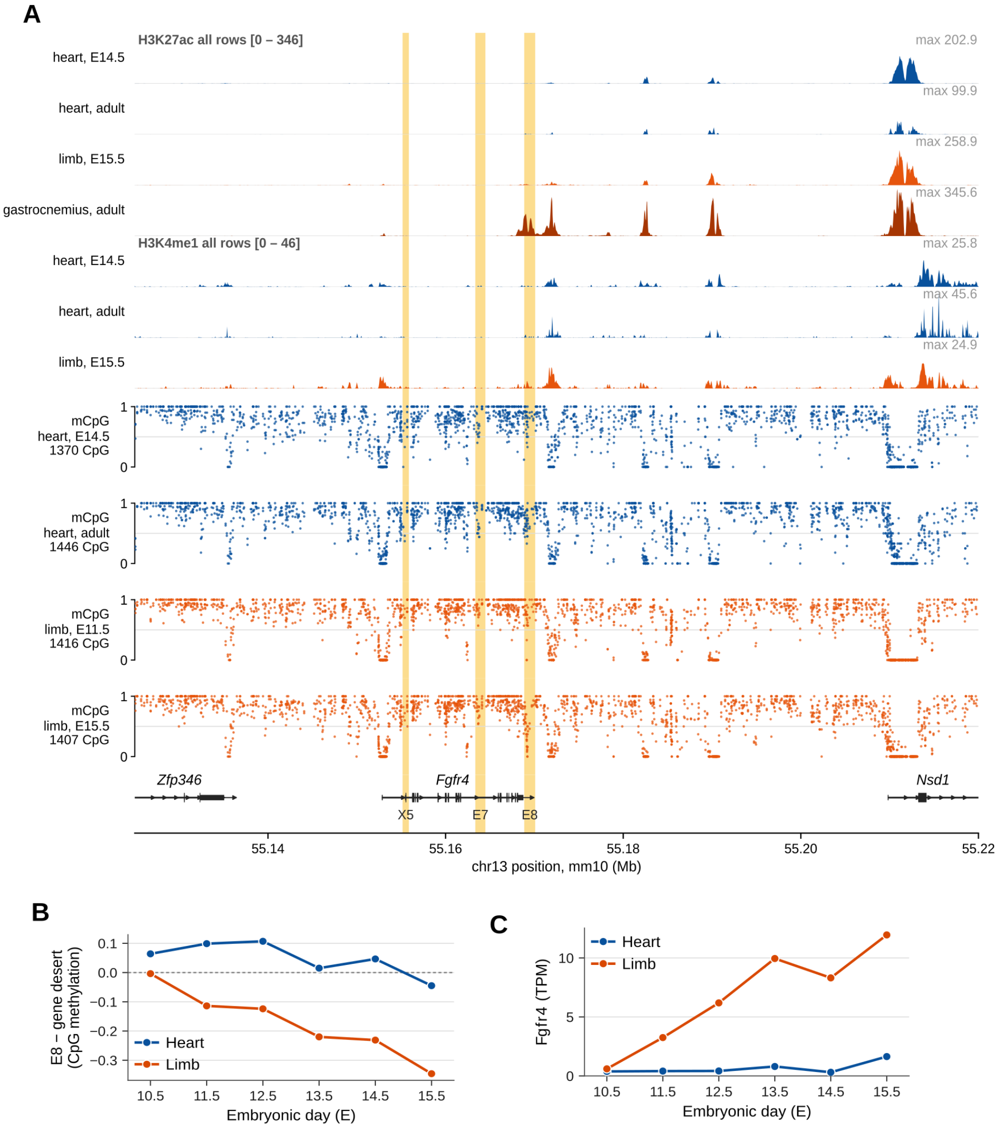



**Supplementary Fig. 2. The mouse Fgfr4 locus during heart and limb development.** **A**, ENCODE mm10 H3K27ac (heart E14.5 and adult, limb E15.5, adult gastrocnemius) and H3K4me1 (heart E14.5 and adult, limb E15.5) over chr13:55,125,000–55,220,000, and per-CpG methylation in heart (E14.5, adult) and limb (E11.5, E15.5). All rows of one mark are on a shared scale with each row’s maximum printed in grey. Bands mark candidate syntenic intervals for X5, E7 and E8, placed by alignment-derived offsets from the Fgfr4 transcription start site. **B**, Difference in mean CpG methylation between the candidate mouse interval corresponding to human E8 and a gene-desert control in the same methylome, in heart and limb between embryonic days 10.5 and 15.5 (one methylation experiment per tissue and stage). **C**, *Fgfr4* expression in heart and limb at the same embryonic stages (one ENCODE RNA-seq experiment per tissue and stage). The methylation and RNA profiles were obtained from separate experiments. E, embryonic day; TPM, transcripts per million.

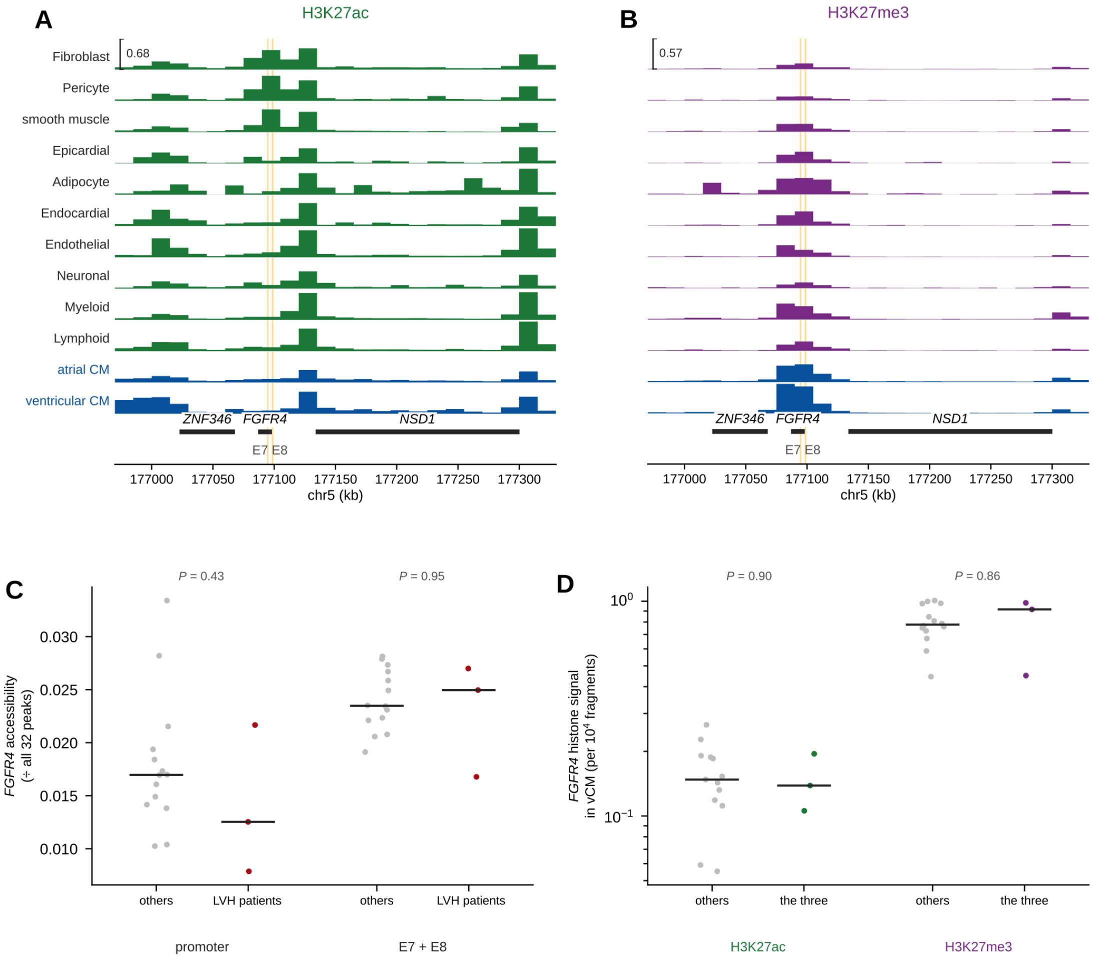



**Supplementary Fig. 3. Cell-type-resolved histone marks at FGFR4, and the multiome donors with reduced kidney function and LVH.** **A**,**B**, H3K27ac (**A**) and H3K27me3 (**B**) across 360 kb at the FGFR4 locus in 12 cardiac cell types of the independent multiome cohort (Paired-Tag; 67,462 and 62,138 nuclei). Each panel has one scale across its rows. Cardiomyocyte rows are drawn in blue. **C**, FGFR4 promoter and E7 + E8 accessibility in ventricular cardiomyocytes per donor, normalised to each donor’s signal over all 32 peaks in the FGFR4 and PTH1R windows, for the three heart-failure donors with eGFR below 60 ml/min/1.73 $m^2$ and LVH against the other heart-failure donors with a recorded eGFR ($n = 14$; two-sided Mann–Whitney test; $P = 0.43$ and 0.95). **D**, H3K27ac and H3K27me3 at FGFR4 in ventricular cardiomyocytes per donor for the same comparison, in donors with at least 30 nuclei ($n = 13$ and 14 other donors; $P = 0.90$ and 0.86). Bars, medians. eGFR, estimated glomerular filtration rate; LVH, left ventricular hypertrophy.

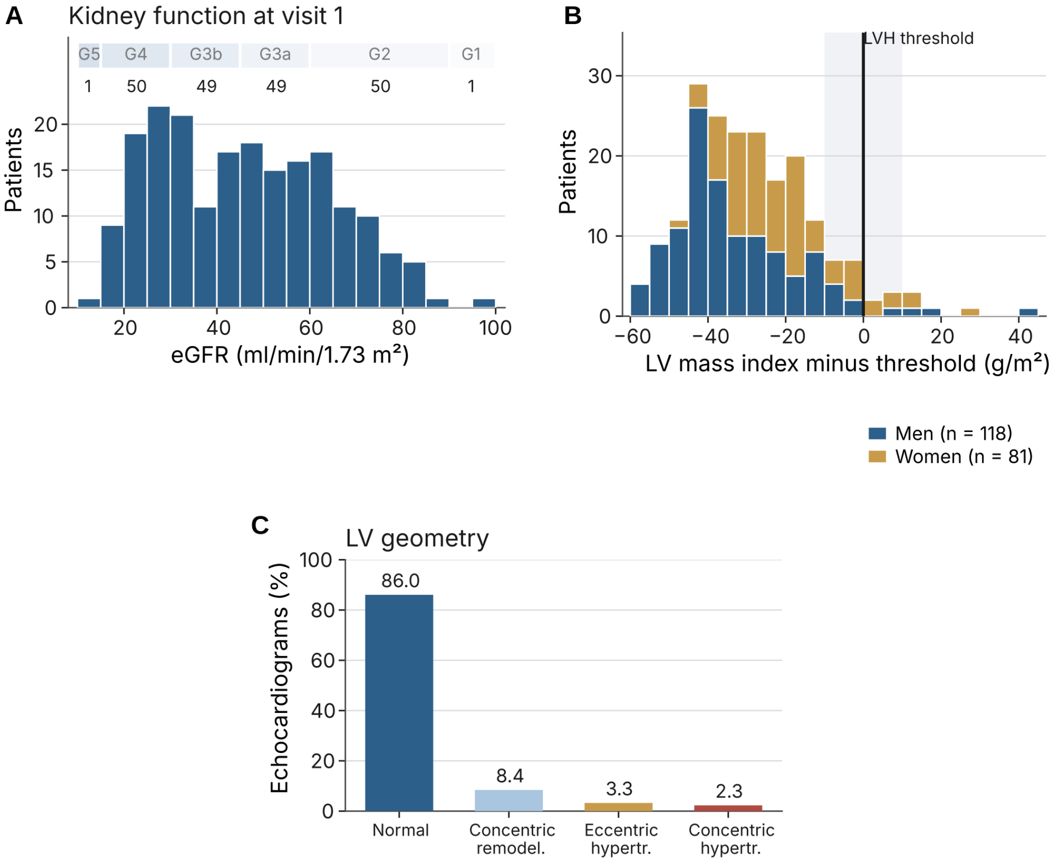



**Supplementary Fig. 4. Characteristics of the clinical cohort.** **A**, eGFR at the first study visit, with CKD stage; eligibility was assessed on the screening eGFR (Supplementary Methods 1). **B**, Baseline LV mass index for each participant as the difference from the sex-specific LVH threshold (115 $g/m^2$ in men, 95 $g/m^2$ in women); shading marks ±10 $g/m^2$. Screening excluded LVH on the reporting clinician’s interpretation, whereas the quantitative definition was applied only in the analysis. **C**, LV geometry across all 523 echocardiograms. CKD, chronic kidney disease; eGFR, estimated glomerular filtration rate (ml/min/1.73 $m^2$); LV, left ventricular; LVH, left ventricular hypertrophy.

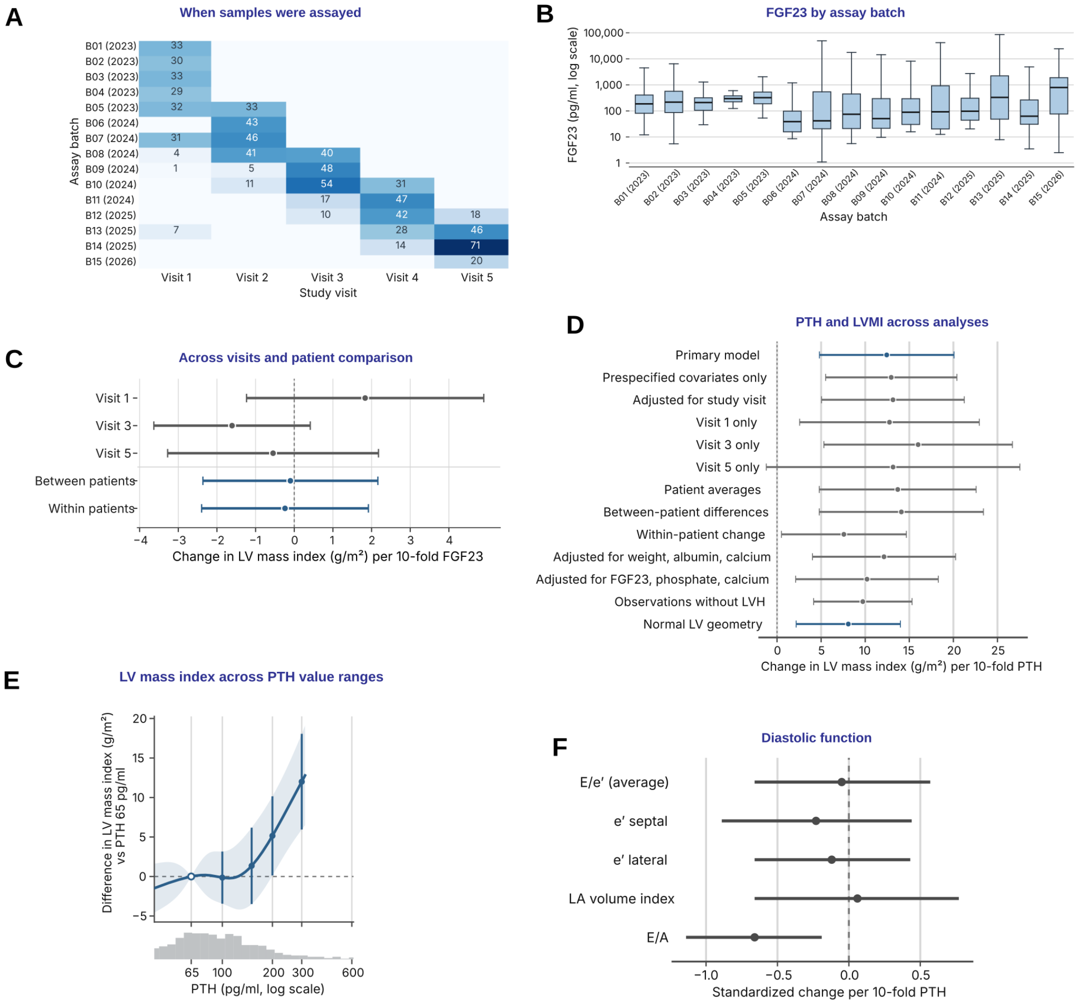


**Supplementary Fig. 5. FGF23 assay batches, repeated measurements and robustness of the mineral-marker associations.** **A**, Number of FGF23 measurements by assay batch and study visit. The 865 measurements from the 200 analysed participants were made in 15 batches between May 2023 and February 2026; nine batches included samples from more than one study visit. **B**, FGF23 concentration by assay batch on a logarithmic scale; boxes denote median and interquartile range and whiskers extend to 1.5 times the interquartile range. Batches are numbered in the order assayed and labelled with the year of the first plate. **C**, FGF23–LV mass index associations at each echocardiographic visit and after decomposition into between- and within-participant components, per tenfold higher FGF23. **D**, Association between $\log_{10}$PTH and LV mass index across model specifications. **E**, Adjusted difference in LV mass index across the PTH distribution relative to 65 pg/ml, from the restricted cubic spline model (five knots). The curve and shading denote the adjusted association and pointwise 95% confidence interval. Points and vertical bars show the contrasts of Supplementary Table 10C, and the histogram shows the distribution of PTH observations. **F**, Associations between PTH and diastolic measures at baseline among participants with normal LV geometry, as standardised change per tenfold higher PTH. In **C**–**F**, models were adjusted for age, sex, body-mass index, systolic and diastolic blood pressure, heart rate and eGFR; points denote estimates and bars 95% confidence intervals, with standard errors clustered on participant. eGFR, estimated glomerular filtration rate; FGF23, fibroblast growth factor 23; LA, left atrial; LV, left ventricular; LVH, left ventricular hypertrophy; PTH, parathyroid hormone.

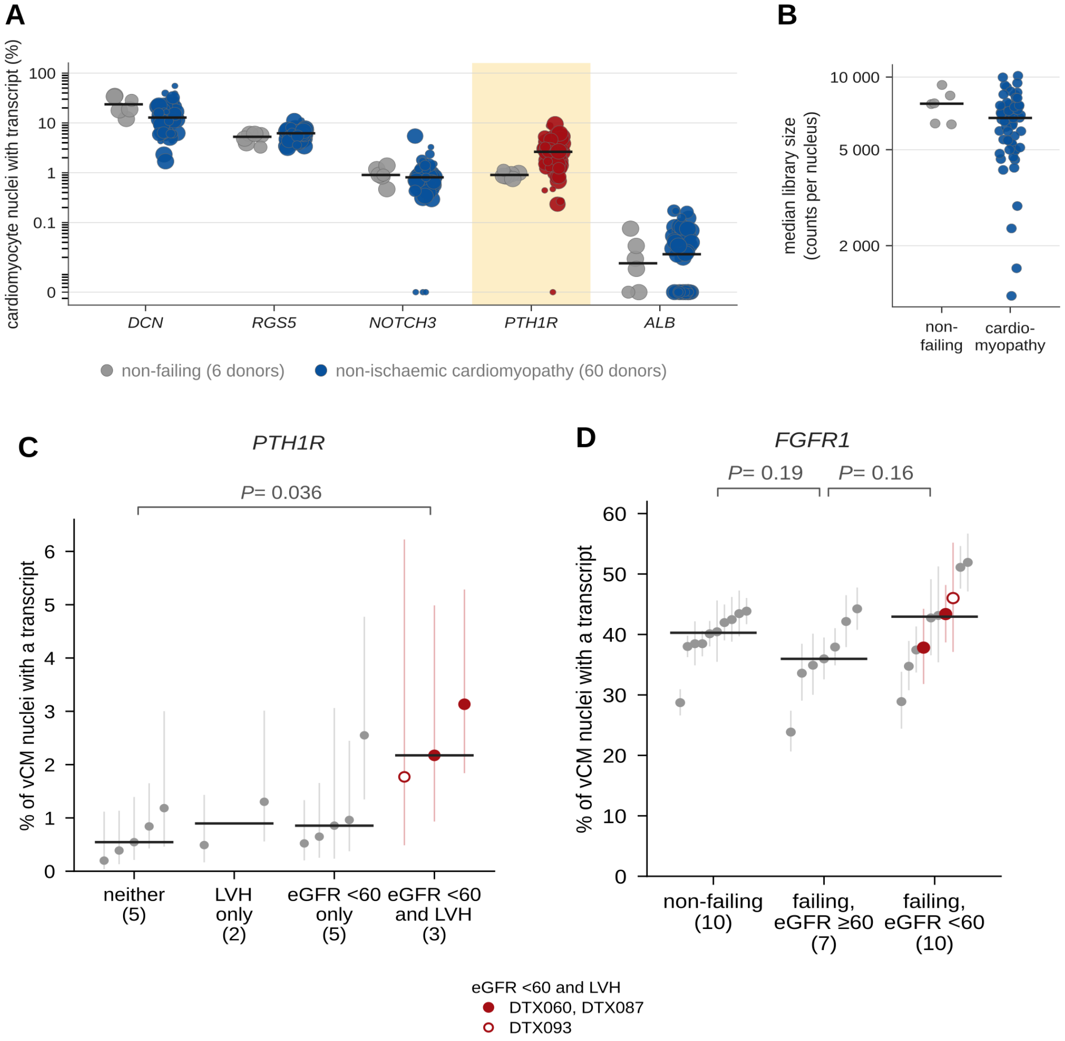



**Supplementary Fig. 6. Cardiomyocyte PTH1R expression in relation to ambient RNA, sequencing depth, kidney function and LVH.** **A**, Percentage of cardiomyocyte nuclei with at least one count of DCN (a fibroblast marker), RGS5 and NOTCH3 (mural-cell markers), PTH1R and ALB (a hepatocyte-expressed gene) in each donor of the Census dataset analysed in Fig. 5F. Non-failing hearts (six donors) and non-ischaemic cardiomyopathy (60 donors). PTH1R is highlighted. Symbol area increases with the number of cardiomyocyte nuclei; bars, medians; donors with no positive nucleus are drawn on the zero line. Two-sided Mann–Whitney P values for the comparison between groups were 0.021 for DCN (lower in cardiomyopathy), 0.10 for RGS5, 0.32 for NOTCH3, 0.0017 for PTH1R and 0.82 for ALB. **B**, Median library size of each donor’s cardiomyocyte nuclei in the same two groups (medians 7,757 and 6,769 counts per nucleus; $P = 0.097$). **C**, PTH1R detection in ventricular cardiomyocytes of the 15 heart-failure donors of the multiome cohort with echocardiographic wall measurements, grouped by the presence of an eGFR below 60 ml/min/1.73 $m^2$ and of LVH. Points, donors; vertical lines, 95% Wilson confidence intervals; bars, medians; numbers in parentheses, donors. **D**, FGFR1 detection in the same nuclei and groups as Fig. 5G. In **C** and **D**, red symbols mark the three donors with both an eGFR below 60 ml/min/1.73 $m^2$ and LVH. CI, confidence interval; eGFR, estimated glomerular filtration rate; LVH, left ventricular hypertrophy; vCM, ventricular cardiomyocyte.

### Supplementary Tables

**Supplementary Table 1. Transcripts of the CKD–MBD axis in the integrated human cardiac atlas.** **A**, Percentage of nuclei with detectable transcript for the 13 genes of Fig. 1A in each annotated cardiac cell population of the integrated human single-nucleus atlas[S4]. Cell-type labels are those of the atlas annotation; nuclei without a resolved cell-type annotation were excluded. Mean normalised expression is given in the Source Data. **B**, Percentage of ventricular cardiomyocyte nuclei with detectable transcript, calculated separately for each of the 202 donors who contributed at least 100 ventricular cardiomyocyte nuclei to the integrated human single-nucleus atlas[S4] (724,615 of 724,971 nuclei; median 2,725 nuclei per donor). **C**, Percentage of ventricular cardiomyocyte nuclei with detectable transcript in non-failing, hypertrophic cardiomyopathy and dilated cardiomyopathy hearts from the single study used for disease comparisons[S5] (Supplementary Fig. 1E). FGFR, fibroblast growth factor receptor; FGF23, fibroblast growth factor 23; IQR, interquartile range; KL, α-Klotho; KLB, β-Klotho; PTH1R, parathyroid hormone 1 receptor.

**Supplementary Table 1A. Detection of CKD–MBD transcripts across cardiac cell types in the integrated atlas (percentage of nuclei).**

| Cell type | Nuclei (n) | FGFR1 | FGFR2 | FGFR3 | FGFR4 | KL | KLB | FGF23 | PTH1R | PTH2R | VDR | CASR | SLC20A1 | SLC20A2 |
| --- | --- | --- | --- | --- | --- | --- | --- | --- | --- | --- | --- | --- | --- | --- |
| Adipocyte | 24,105 | 39.544 | 6.268 | 0.199 | 0.145 | 1.124 | 29.558 | 0.149 | 3.199 | 2.219 | 0.904 | 0.183 | 10.263 | 42.879 |
| Cardiac endothelial cell | 329,238 | 18.306 | 0.289 | 0.797 | 0.041 | 3.611 | 0.144 | 0.311 | 0.330 | 0.725 | 0.143 | 0.039 | 6.426 | 7.611 |
| Cardiac neuron | 25,705 | 11.329 | 0.440 | 0.167 | 0.144 | 0.373 | 0.335 | 0.132 | 1.860 | 0.747 | 0.455 | 0.051 | 5.022 | 18.946 |
| Endocardial cell | 46,555 | 18.344 | 0.591 | 4.827 | 0.090 | 1.822 | 0.281 | 0.314 | 0.986 | 1.001 | 0.522 | 0.116 | 22.260 | 20.195 |
| Endothelial cell of lymphatic vessel | 12,506 | 19.751 | 0.360 | 0.360 | 0.208 | 1.016 | 0.248 | 0.064 | 0.992 | 0.712 | 0.416 | 0.064 | 5.269 | 21.654 |
| Fibroblast of cardiac tissue | 590,066 | 36.448 | 1.644 | 0.187 | 0.460 | 0.934 | 0.338 | 0.058 | 3.098 | 0.853 | 1.580 | 0.107 | 15.738 | 23.639 |
| Lymphocyte | 56,302 | 2.293 | 0.362 | 0.053 | 0.039 | 0.179 | 0.156 | 0.048 | 0.673 | 0.590 | 0.622 | 0.085 | 12.685 | 10.699 |
| Macrophage | 215,257 | 12.790 | 0.178 | 0.039 | 0.036 | 1.770 | 0.174 | 0.066 | 0.162 | 1.576 | 3.412 | 0.275 | 11.434 | 13.624 |
| Mast cell | 11,377 | 6.601 | 1.450 | 0.149 | 0.114 | 0.316 | 0.220 | 0.062 | 8.262 | 3.753 | 0.580 | 0.114 | 5.494 | 12.182 |
| Mesothelial cell of epicardium | 2,914 | 31.709 | 12.251 | 0.172 | 0.309 | 0.309 | 0.206 | 0.034 | 0.343 | 1.167 | 2.265 | 0.103 | 38.916 | 21.208 |
| Pericyte | 278,395 | 3.311 | 0.153 | 0.245 | 0.232 | 0.067 | 0.168 | 0.074 | 35.488 | 0.451 | 0.090 | 0.036 | 0.855 | 13.554 |
| Regular atrial cardiac myocyte | 64,879 | 35.390 | 5.012 | 0.046 | 0.096 | 0.348 | 0.555 | 0.288 | 2.337 | 2.576 | 0.609 | 0.227 | 8.673 | 64.690 |
| Regular ventricular cardiac myocyte | 724,971 | 40.615 | 0.471 | 0.024 | 0.061 | 0.148 | 0.608 | 0.419 | 1.361 | 2.245 | 0.417 | 0.197 | 9.838 | 69.926 |
| Vascular associated smooth muscle cell | 83,398 | 11.072 | 0.463 | 0.572 | 0.295 | 0.153 | 0.221 | 0.070 | 21.888 | 0.637 | 0.155 | 0.048 | 2.010 | 24.161 |

**Supplementary Table 1B. Detection of FGF-receptor, Klotho-family, FGF23 and PTH-receptor transcripts in the ventricular cardiomyocytes of individual donors.**

| Transcript | Donors (n) | Median detection, % (IQR) | Range, % | Donors with no detection | Donors with detection >0.5% | Donors with detection >1% |
| --- | --- | --- | --- | --- | --- | --- |
| FGFR1 | 202 | 39.893 (30.367–51.887) | 0.118–79.537 | 0 | 201 | 201 |
| FGFR2 | 202 | 0.428 (0.187–0.686) | 0.000–2.273 | 26 | 85 | 16 |
| FGFR3 | 202 | 0.000 (0.000–0.025) | 0.000–0.606 | 133 | 2 | 0 |
| KLB | 202 | 0.518 (0.200–0.864) | 0.000–3.761 | 28 | 105 | 36 |
| KL | 202 | 0.077 (0.000–0.165) | 0.000–1.577 | 72 | 13 | 3 |
| FGFR4 | 202 | 0.041 (0.000–0.098) | 0.000–0.524 | 81 | 2 | 0 |
| FGF23 | 202 | 0.336 (0.080–0.699) | 0.000–3.102 | 36 | 71 | 22 |
| PTH1R | 202 | 0.655 (0.215–1.599) | 0.000–8.816 | 13 | 120 | 79 |

**Supplementary Table 1C. Detection of FGF-receptor, Klotho-family and FGF23 transcripts in ventricular cardiomyocytes of one study, by disease state (percentage of nuclei).**

| Disease state (nuclei) | FGFR1 | FGFR2 | FGFR3 | KLB | KL | FGFR4 | FGF23 |
| --- | --- | --- | --- | --- | --- | --- | --- |
| Non-failing (63,977) | 42.321 | 0.333 | 0.020 | 0.678 | 0.092 | 0.042 | 0.309 |
| Hypertrophic cardiomyopathy (58,761) | 45.791 | 0.444 | 0.029 | 0.778 | 0.352 | 0.094 | 0.431 |
| Dilated cardiomyopathy (36,131) | 61.374 | 0.686 | 0.008 | 1.281 | 0.091 | 0.094 | 0.659 |

**Supplementary Table 2. Receptor transcripts in an independent multiome cohort. A**, Detection of FGFR1, FGFR2, FGFR3, FGFR4, KL, KLB, PTH1R, PTH2R, FGF23, VDR, CASR, SLC20A1 and SLC20A2 transcripts in each of 12 cardiac cell types of the Paired-Tag RNA data of Xie et al. (131,297 nuclei; Zenodo 15232790). Detection is the percentage of nuclei with at least one count; mean expression is the mean of log(1 + counts per 10,000) over all nuclei of the type. Cell-type labels are those of the study. **B**, Heart failure against non-failing hearts in ventricular cardiomyocytes, from the study’s DESeq2 results (its Table S15): base mean, log2 fold change with its standard error, P value and Benjamini–Hochberg-adjusted P value. CP10k, counts per 10,000; SE, standard error. *Provided as sheets ‘Table 2A’, ‘Table 2B’ of Supplementary_Tables_2-6_and_11.xlsx.*

**Supplementary Table 3. Candidate regulatory elements at FGFR4: selection criteria and outcomes.** One row per element in the FGFR4 window (chr5:177,060,000–177,140,000, GRCh38; 17 elements including the promoter). Selection criteria (C1–C4), none of which uses DNA methylation or H3K27ac: C1, ENCODE cCRE class enhancer-like; C2, accessible in adult left-ventricular DNase-seq in at least 5 biosamples; C3, H3K4me1 at least 1.0 in adult left ventricle; C4, linked to FGFR4 by scE2G in at least 4 of 89 fetal-heart cell types or by ENCODE-rE2G in at least one heart biosample. Outcomes measured afterwards: H3K27ac, the H3K4me1/H3K27ac track-score ratio (bulk histone-track filter, ratio $\geq 1$), and mean CpG methylation in sorted cardiomyocytes and heart fibroblasts (Loyfer et al. atlas). Elements selected for further analysis met all four criteria, passed the bulk histone-track filter, and differed by at least 0.5 between cardiomyocytes and fibroblasts. cCRE, candidate cis-regulatory element; CM, cardiomyocyte; E2G, enhancer-to-gene; LV, left ventricle; mCpG, CpG methylation fraction. Provided as sheet ‘Table 3’ of Supplementary_Tables_2-6_and_11.xlsx.

**Supplementary Table 4. DNA methylation and H3K27ac at FGFR4 regulatory regions across human developmental and myogenic populations.** **A**, Mean CpG methylation fraction, number of strand-specific CpG records (columns headed ‘CpGs’; each CpG contributes up to two, one per strand) and median read coverage per region in the nine ENCODE whole-genome bisulfite sequencing methylomes of Fig. 3B (pluripotent cells, mesoderm, embryonic heart, left ventricle and skeletal myoblasts), read from bedMethyl files with CpGs covered by fewer than 3 reads excluded. The gene-desert region (chr5:176,500,000–176,520,000) is the per-sample control for the methylation scale. **B**, Mean H3K27ac signal (−log10 signal P value) over each region, for the four ENCODE experiments shown with adult left ventricle in Fig. 3A (pluripotent cells, cardiomyocytes differentiated in vitro, skeletal myoblasts and myotubes). Files averaged are the preferred-default replicate files of each experiment. Provided as sheets ‘Table 4A’, ‘Table 4B’ of Supplementary_Tables_2-6_and_11.xlsx.

**Supplementary Table 5. Mouse Fgfr4 locus: methylation, chromatin and expression over candidate syntenic intervals.** **A**, Mean CpG methylation over the candidate syntenic mouse intervals for the FGFR4 promoter, X5, E7 and E8 and at a gene-desert control in 13 ENCODE mouse methylomes (limb and heart at embryonic days 10.5–15.5, and heart at 2 months), with the E8 value relative to the sample’s gene desert (Supplementary Fig. 2A,B); columns headed ‘CpGs’ give strand-specific CpG records, as in Supplementary Table 4A. **B**, H3K27ac and H3K4me1 signal (−log10 signal P value) over the same intervals in the seven ENCODE experiments shown in Supplementary Fig. 2A (heart, limb and adult gastrocnemius). **C**, Fgfr4 expression (transcripts per million) in ENCODE polyA RNA-seq of limb and heart at embryonic days 10.5–15.5 (Supplementary Fig. 2C). Intervals were placed by alignment-derived offsets from the Fgfr4 transcription start site (mm10 chr13:55,152,817). E, embryonic day; TPM, transcripts per million. Provided as sheets ‘Table 5A’, ‘Table 5B’, ‘Table 5C’ of Supplementary_Tables_2-6_and_11.xlsx.

**Supplementary Table 6. FGFR4 transcripts, accessibility and histone state in the multiome cohort by kidney function and donor.** **A**, Ventricular cardiomyocyte nuclei with FGFR4, PTH1R or FGFR1 transcripts, pooled within eGFR band (non-failing donors as reference; heart-failure donors grouped by eGFR from the study’s Table S1), with 95% Wilson confidence intervals. B, The same per donor, with each donor’s number of nuclei and median UMI per nucleus and, for heart-failure donors, LV mass index, relative wall thickness, LVH and LV geometry calculated from the recorded dimensions (Supplementary Methods 5). **C**, Ventricular cardiomyocyte accessibility per donor (40 donors), in counts per 10,000 fragments per nucleus averaged over nuclei, for the FGFR4 promoter peak and summed over the FGFR4 E7 + E8 peaks, with each donor’s total over all 32 peaks in the FGFR4 and PTH1R windows; normalised values are divided by the donor’s all-peak total and then by the non-failing median. The 95% interval for E7 + E8 is from 2,000 bootstrap resamples of that donor’s nuclei. D, H3K27ac and H3K27me3 signal at FGFR4 and MYH7 in fibroblasts, smooth muscle cells and ventricular cardiomyocytes per donor, summed over the two 15-kb bins spanning each gene, normalised per nucleus and averaged over the nuclei of each cell type; comparisons between cell types required at least 30 nuclei of each. eGFR, estimated glomerular filtration rate (ml/min/1.73 $m^2$); HF, heart failure; UMI, unique molecular identifier; vCM, ventricular cardiomyocyte. *Provided as sheets ‘Table 6A’, ‘Table 6B’, ‘Table 6C’, ‘Table 6D’ of Supplementary_Tables_2-6_and_11.xlsx.*

**Supplementary Table 7. Information regarding the study cohort, comprising screening exclusions, baseline left ventricular hypertrophy, and characteristics over the follow-up period.** **A**, Reasons recorded for the 14 patients excluded at eligibility screening (five women and nine men). Reasons are not mutually exclusive, and some patients had more than one. **B**, Summary of the 11 participants meeting the quantitative LVH definition on the baseline study echocardiogram (LV mass index >115 $g/m^2$ in men or >95 $g/m^2$ in women). **C**, Clinical and biochemical characteristics at study visits 1–5 and echocardiographic characteristics at visits 1, 3, and 5, with the number of contributing participants shown for each measure. Values are median (n) except LV measures, which are mean (n); echocardiography was performed at visits 1, 3, and 5 only. BP, blood pressure; CKD, chronic kidney disease; eGFR, estimated glomerular filtration rate; FGF23, fibroblast growth factor 23; LV, left ventricular; LVH, left ventricular hypertrophy; LVMI, LV mass index; PTH, parathyroid hormone; RWT, relative wall thickness.

**Supplementary Table 7A. Screening exclusions (n = 14).**

| Recorded reason for exclusion | Patients, n |
| --- | --- |
| Hypertension recorded as concurrent with or following CKD | 6 |
| Hypertension, onset not recorded | 2 |

| Recorded reason for exclusion | Patients, n |
|---|---|
| Hypertension predating the diagnosis of CKD | 1 |
| eGFR below the eligibility range (<15 ml/min/1.73 $m^2$) | 3 |
| eGFR above the eligibility range (>90 ml/min/1.73 $m^2$) | 2 |
| eGFR within normal range; no indication of CKD | 2 |
| Prevalent left ventricular hypertrophy | 2 |
| Previous myocardial infarction or ischaemic heart disease | 1 |

**Supplementary Table 7B. Participants meeting quantitative LVH criteria at baseline (n = 11).**

| Characteristic | Women | Men | All |
|---|---|---|---|
| Participants meeting the definition, n | 7 | 4 | 11 |
| LVMI, range ($g/m^2$) | 97.8–124.0 | 120.9–155.1 | 97.8–155.1 |
| Sex-specific threshold ($g/m^2$) | 95 | 115 | |
| LVMI less than 10% above the threshold, n | 4 | 1 | 5 |
| LVMI 10–20% above the threshold, n | 2 | 2 | 4 |
| LVMI more than 20% above the threshold, n | 1 | 1 | 2 |
| Eccentric hypertrophy, n | 5 | 2 | 7 |
| Concentric hypertrophy, n | 2 | 2 | 4 |

**Supplementary Table 7C. Characteristics at each study visit.**

| Variable | Visit 1 | Visit 2 | Visit 3 | Visit 4 | Visit 5 |
|---|---|---|---|---|---|
| Attended patients | 200 | 179 | 169 | 162 | 155 |
| eGFR (ml/min/1.73 $m^2$) | 45.1 (200) | 44.9 (179) | 45.4 (169) | 44.5 (162) | 45.1 (155) |
| Creatinine (μmol/l) | 148.5 (200) | 153.0 (179) | 149.0 (169) | 147.0 (162) | 143.0 (155) |
| PTH (pg/ml) | 76.7 (200) | 85.5 (178) | 87.4 (169) | 89.4 (162) | 93.6 (155) |
| FGF23 (pg/ml) | 261.6 (200) | 85.6 (179) | 79.4 (169) | 117.3 (162) | 92.1 (155) |
| Phosphate (mmol/l) | 1.1 (200) | 1.1 (179) | 1.1 (169) | 1.1 (162) | 1.0 (155) |
| Calcium (mmol/l) | 2.3 (200) | 2.3 (179) | 2.3 (169) | 2.3 (162) | 2.3 (155) |
| Albumin (g/l) | 41.7 (200) | 40.9 (179) | 40.5 (169) | 40.7 (162) | 40.9 (155) |
| Systolic BP (mm Hg) | 131 (200) | 131 (179) | 127 (169) | 126 (162) | 124 (155) |
| Diastolic BP (mm Hg) | 76 (200) | 77 (179) | 74 (169) | 74 (162) | 72 (155) |
| LV mass index ($g/m^2$) | 78.7 (199) | — | 78.9 (169) | — | 78.4 (155) |
| Relative wall thickness | 0.35 (199) | — | 0.36 (169) | — | 0.36 (155) |
| Septal thickness, diastole (mm) | 8.7 (199) | — | 8.8 (169) | — | 8.8 (155) |
| LV diameter, diastole (mm) | 45.4 (199) | — | 45.1 (169) | — | 45.1 (155) |

**Supplementary Table 8. FGF23 in relation to kidney function and to LV mass index.** **A**, Measured plasma FGF23 across all 865 visits of the 200 participants, including values below the limit of quantification at their extrapolated concentrations unless stated. Correlations are Spearman rank correlations. Differences per 10 ml/min/1.73 $m^2$ higher eGFR are from linear regression of $\log_{10}$FGF23 on eGFR with the stated fixed effects and standard errors clustered by participant, expressed as percentage difference in FGF23. **B**, Associations between $\log_{10}$ FGF23 and LV mass index across model specifications, individual study visits, assay batch, quantification criteria, and observations with normal LV geometry. Estimates denote the change in LV mass index ($g/m^2$) per 10-fold higher FGF23, or per SD of the $\log_{10}$-transformed concentration where stated (0.862 for FGF23 and 0.276 for PTH). Models were adjusted for age, sex, body-mass index, systolic and diastolic blood pressure, heart rate, and eGFR, with standard errors clustered by participant. Quantification restrictions are defined in Supplementary Methods 3. The batch-adjusted model includes the 15 assay batches as fixed effects. The reduced covariate set is the set prespecified for the diastolic analyses (age, sex, body-mass index, systolic blood pressure and eGFR), also used for PTH in Supplementary Table 10A. Corrected estimates are divided by the reliability of a single measurement of the exposure (Supplementary Methods 3), with 95% CIs from 2,000 participant-level cluster-bootstrap resamples; *P* values are not given for these rows. PTH rows are from the primary PTH model and are shown for comparison. CI, confidence interval; eGFR, estimated glomerular filtration rate; FGF23, fibroblast growth factor 23; LV, left ventricular; PTH, parathyroid hormone; SD, standard deviation.

#### Supplementary Table 8A. Relation of measured FGF23 to kidney function and mineral-metabolism markers.

| Measure | n (visits) | Value (95% CI) |
| --- | --- | --- |
| Spearman correlation with eGFR, all visits | 865 | −0.38 |
| Visit 1 | 200 | −0.34 |
| Visit 2 | 179 | −0.31 |
| Visit 3 | 169 | −0.47 |
| Visit 4 | 162 | −0.45 |
| Visit 5 | 155 | −0.43 |
| Quantifiable values only | 628 | −0.23 |
| Spearman correlation with phosphate, all visits | 865 | 0.27 |
| Spearman correlation with PTH, all visits | 864 | 0.28 |
| Median FGF23 (pg/ml), eGFR ≥60 ml/min/1.73 $m^2$ | 237 | 40.6 |
| eGFR 45–59 | 196 | 119.8 |
| eGFR 30–44 | 191 | 117.3 |
| eGFR <30 | 241 | 336.0 |
| Difference in FGF23 per 10 ml/min/1.73 $m^2$ higher eGFR, visit-adjusted | 865 | −26.7% (−34.5% to −18.0%) |
| Visit- and batch-adjusted | 865 | −25.8% (−33.6% to −17.1%) |

**Supplementary Table 8B. FGF23 and LV mass index.**

| Specification | n (patients) | Estimate (95% CI) | *P* |
| --- | --- | --- | --- |
| Primary model | 523 (200) | −0.12 (−2.07 to 1.83) | 0.903 |
| Reduced covariate set | 523 (200) | −0.26 (−2.21 to 1.69) | 0.792 |
| Visit 1 | 199 (199) | 1.83 (−1.23 to 4.90) | 0.241 |
| Visit 3 | 169 (169) | −1.61 (−3.63 to 0.41) | 0.119 |
| Visit 5 | 155 (155) | −0.55 (−3.28 to 2.18) | 0.694 |
| Adjusted for assay batch | 523 (200) | 0.16 (−1.87 to 2.19) | 0.881 |

| Specification | n (patients) | Estimate (95% CI) | *P* |
| --- | --- | --- | --- |
| Quantifiable values only (excluding values reported below the limit of quantification) | 398 (195) | −1.11 (−3.86 to 1.64) | 0.428 |
| Within calibrated range (78.1–5,000 pg/ml) | 287 (160) | −0.08 (−4.86 to 4.70) | 0.974 |
| Normal LV geometry | 450 (191) | −0.16 (−1.90 to 1.58) | 0.854 |
| Corrected for measurement error (reliability 0.78) | 523 (200) | −0.15 (−2.51 to 2.55) | |
| Per SD of $\log_{10}$FGF23, uncorrected | 523 (200) | −0.10 (−1.78 to 1.57) | 0.903 |
| Per SD of $\log_{10}$FGF23, corrected | 523 (200) | −0.13 (−2.16 to 2.20) | |
| Per SD of $\log_{10}$PTH, uncorrected (comparator) | 523 (200) | 3.44 (1.33 to 5.54) | 0.001 |
| Per SD of $\log_{10}$PTH, corrected (comparator) | 523 (200) | 5.52 (2.16 to 9.00) | |

**Supplementary Table 9. Mineral-metabolism and kidney markers and LV mass index. A,** Standardised associations of each marker with LV mass index (Fig. 5C). **B,** Difference between the standardised PTH and FGF23 associations with LV mass index when both markers were modelled jointly (Fig. 5D); percentile 95% CIs from 2,000 patient-cluster bootstrap resamples, with PTH and FGF23 standardised within each set of observations and each resample, and inference carried by the interval. **C,** Associations of the four mineral-metabolism markers with myocardial wall thickness and LV chamber dimensions, with outcomes in native units per SD of each marker. **D,** PTH and phosphate mutually adjusted (Fig. 5E), each exposure additionally adjusted for the other (per SD). Anatomical measure outcomes are in native units and LV mass index in $g/m^2$. Models were adjusted for age, sex, body-mass index, systolic and diastolic blood pressure, heart rate, and eGFR, with cluster-robust standard errors on patient. The eGFR estimate in Supplementary Table 9A is not adjusted for eGFR itself and is not directly comparable in magnitude with the other estimates. CI, confidence interval; eGFR, estimated glomerular filtration rate; FGF23, fibroblast growth factor 23; LV, left ventricular; LVH, left ventricular hypertrophy; PTH, parathyroid hormone; SD, standard deviation.

#### Supplementary Table 9A. Standardised associations with LV mass index.

| Marker | n (patients) | Estimate (95% CI), $g/m^2$ per SD | *P* |
| --- | --- | --- | --- |
| PTH | 523 (200) | 3.44 (1.33 to 5.54) | 0.001 |
| Phosphate | 523 (200) | 2.44 (0.49 to 4.38) | 0.014 |
| Calcium | 523 (200) | −1.55 (−3.37 to 0.27) | 0.095 |
| eGFR | 523 (200) | −3.25 (−5.95 to −0.55) | 0.018 |
| Albumin | 523 (200) | −1.93 (−4.57 to 0.71) | 0.152 |
| FGF23 | 523 (200) | −0.10 (−1.78 to 1.57) | 0.903 |

##### Supplementary Table 9B. PTH versus FGF23, modelled jointly.

| Observations | n (patients) | Difference, PTH − FGF23 (95% CI), $g/m^2$ per SD | *P* |
| --- | --- | --- | --- |
| All observations | 523 (200) | 3.62 (0.76 to 6.33) | — |
| Without LVH | 494 (195) | 3.15 (1.02 to 5.26) | — |
| Normal LV geometry | 450 (191) | 2.41 (0.23 to 4.65) | — |
| Baseline only | 199 (199) | 1.84 (−1.49 to 5.09) | — |

##### Supplementary Table 9C. Anatomical associations of the four mineral-metabolism markers.

| Marker | Outcome | n (patients) | Estimate (95% CI), native units per SD | *P* |
| --- | --- | --- | --- | --- |
| PTH | Septum, diastole | 523 (200) | 0.203 (0.052 to 0.354) | 0.009 |
| PTH | Septum, systole | 523 (200) | 0.300 (0.115 to 0.485) | 0.001 |
| PTH | Posterior wall, diastole | 523 (200) | 0.163 (0.020 to 0.307) | 0.026 |
| PTH | LV diameter, diastole | 523 (200) | 0.225 (−0.191 to 0.641) | 0.288 |
| PTH | LV diameter, systole | 523 (200) | 0.049 (−0.315 to 0.412) | 0.794 |
| PTH | Relative wall thickness | 523 (200) | 0.006 (−0.001 to 0.012) | 0.119 |

| Marker | Outcome | n (patients) | Estimate (95% CI), native units per SD | *P* |
| --- | --- | --- | --- | --- |
| Phosphate | Septum, diastole | 523 (200) | 0.112 (−0.025 to 0.248) | 0.108 |
| Phosphate | Septum, systole | 523 (200) | 0.016 (−0.143 to 0.175) | 0.841 |
| Phosphate | Posterior wall, diastole | 523 (200) | 0.102 (−0.029 to 0.233) | 0.126 |
| Phosphate | LV diameter, diastole | 523 (200) | 0.315 (−0.039 to 0.668) | 0.082 |
| Phosphate | LV diameter, systole | 523 (200) | 0.339 (0.063 to 0.616) | 0.016 |
| Phosphate | Relative wall thickness | 523 (200) | 0.002 (−0.004 to 0.008) | 0.548 |
| Calcium | Septum, diastole | 523 (200) | −0.025 (−0.140 to 0.091) | 0.673 |
| Calcium | Septum, systole | 523 (200) | −0.007 (−0.164 to 0.150) | 0.935 |
| Calcium | Posterior wall, diastole | 523 (200) | 0.016 (−0.091 to 0.124) | 0.764 |
| Calcium | LV diameter, diastole | 523 (200) | −0.359 (−0.701 to −0.017) | 0.040 |
| Calcium | LV diameter, systole | 523 (200) | −0.251 (−0.536 to 0.034) | 0.084 |
| Calcium | Relative wall thickness | 523 (200) | 0.004 (−0.001 to 0.008) | 0.131 |
| Albumin | Septum, diastole | 523 (200) | −0.017 (−0.166 to 0.132) | 0.822 |
| Albumin | Septum, systole | 523 (200) | −0.020 (−0.192 to 0.152) | 0.819 |
| Albumin | Posterior wall, diastole | 523 (200) | −0.011 (−0.129 to 0.107) | 0.859 |
| Albumin | LV diameter, diastole | 523 (200) | −0.513 (−0.931 to −0.096) | 0.016 |
| Albumin | LV diameter, systole | 523 (200) | −0.400 (−0.712 to −0.087) | 0.012 |
| Albumin | Relative wall thickness | 523 (200) | 0.003 (−0.002 to 0.008) | 0.202 |

**Supplementary Table 9D. PTH and phosphate, mutually adjusted.**

| Outcome | Exposure | Estimate (95% CI) | *P* |
| --- | --- | --- | --- |
| Septum, diastole | PTH | 0.193 (0.046 to 0.339) | 0.010 |
| Septum, diastole | Phosphate | 0.094 (−0.032 to 0.221) | 0.144 |
| Septum, systole | PTH | 0.302 (0.117 to 0.487) | 0.001 |
| Septum, systole | Phosphate | −0.011 (−0.163 to 0.141) | 0.888 |
| Posterior wall, diastole | PTH | 0.154 (0.015 to 0.293) | 0.030 |
| Posterior wall, diastole | Phosphate | 0.088 (−0.034 to 0.211) | 0.158 |
| LV diameter, diastole | PTH | 0.193 (−0.229 to 0.615) | 0.370 |
| LV diameter, diastole | Phosphate | 0.297 (−0.062 to 0.656) | 0.105 |
| LV diameter, systole | PTH | 0.012 (−0.354 to 0.378) | 0.949 |
| LV diameter, systole | Phosphate | 0.338 (0.057 to 0.619) | 0.018 |
| Relative wall thickness | PTH | 0.005 (−0.002 to 0.012) | 0.126 |
| Relative wall thickness | Phosphate | 0.001 (−0.005 to 0.007) | 0.645 |
| LV mass index | PTH | 3.21 (1.20 to 5.21) | 0.002 |
| LV mass index | Phosphate | 2.15 (0.37 to 3.93) | 0.018 |

**Supplementary Table 10. PTH and cardiac structure and function. A,** PTH and LV mass index across model specifications (Supplementary Fig. 5D); the eGFR rows give the interaction between $\log_{10}$PTH and eGFR and the PTH association estimated from that model at four values of eGFR. **B,** Diastolic measures at baseline among participants with normal LV geometry (Supplementary Fig. 5F), as standardised change per 10-fold higher exposure, under the primary covariate set (age, sex, body-mass index, systolic and diastolic blood pressure, heart rate, and eGFR) and the prespecified covariate set (age, sex, body-mass index, systolic blood pressure, and eGFR), with one observation per patient. Age rows are a physiological positive control in native units per year, and E/A was recomputed from the E and A velocities. **C,** Adjusted LV mass index contrasts relative to 65 pg/ml from the restricted cubic spline model of Supplementary Fig. 5E (five knots), followed by the differences in LV mass index between groups of PTH relative to the upper limit of the assay’s reference interval (68.3 pg/ml), each compared with concentrations up to that limit (188 echocardiograms from 96 patients). Primary models were adjusted for age, sex, body-mass index, systolic and diastolic blood pressure, heart rate, and eGFR, with cluster-robust standard errors on patient. CI, confidence interval; eGFR, estimated glomerular filtration rate; FGF23, fibroblast growth factor 23; LA, left atrial; LV, left ventricular; PTH, parathyroid hormone.

#### Supplementary Table 10A. PTH and LV mass index across model specifications.

| Specification | n (patients) | Estimate (95% CI), $g/m^2$ per 10-fold PTH | *P* |
| --- | --- | --- | --- |
| Primary model | 523 (200) | 12.44 (4.81 to 20.07) | 0.001 |

| Specification | n (patients) | Estimate (95% CI), $g/m^2$ per 10-fold PTH | *P* |
| --- | --- | --- | --- |
| Reduced covariate set | 523 (200) | 12.95 (5.51 to 20.40) | <0.001 |
| Visit 1 | 199 (199) | 12.75 (2.56 to 22.94) | 0.014 |
| Visit 3 | 169 (169) | 16.00 (5.31 to 26.70) | 0.003 |
| Visit 5 | 155 (155) | 13.16 (−1.22 to 27.54) | 0.073 |
| Non-hypertrophic only | 494 (195) | 9.73 (4.15 to 15.31) | <0.001 |
| Normal LV geometry | 450 (191) | 8.08 (2.17 to 13.99) | 0.007 |
| Volume proxies adjusted | 523 (200) | 12.13 (4.02 to 20.25) | 0.003 |
| Patient means | 200 (200) | 13.69 (4.79 to 22.58) | 0.003 |
| Between patients | 523 (200) | 14.10 (4.79 to 23.41) | 0.003 |
| Within patients | 523 (200) | 7.58 (0.50 to 14.67) | 0.036 |
| Visit-adjusted | 523 (200) | 13.15 (5.05 to 21.24) | 0.001 |
| FGF23, phosphate and calcium adjusted | 523 (200) | 10.20 (2.11 to 18.29) | 0.013 |
| PTH × eGFR interaction (per 10 ml/min/1.73 $m^2$ higher eGFR) | 523 (200) | −5.18 (−8.61 to −1.75) | 0.003 |
| At eGFR 60 ml/min/1.73 $m^2$ | 523 (200) | 1.19 (−10.20 to 12.59) | 0.838 |
| At eGFR 45 ml/min/1.73 $m^2$ | 523 (200) | 8.97 (0.67 to 17.26) | 0.034 |
| At eGFR 30 ml/min/1.73 $m^2$ | 523 (200) | 16.74 (8.95 to 24.53) | <0.001 |
| At eGFR 15 ml/min/1.73 $m^2$ | 523 (200) | 24.51 (14.23 to 34.79) | <0.001 |
| Indexed to $height^{2.7}$ ($g/m^{2.7}$) | 523 (200) | 5.96 (2.58 to 9.34) | <0.001 |

**Supplementary Table 10B. Diastolic measures at baseline, participants with normal LV geometry.**

| Exposure | Outcome | Covariates | n | Estimate (95% CI) | *P* |
| --- | --- | --- | --- | --- | --- |
| PTH | E/e′ (average) | primary | 172 | −0.05 (−0.66 to 0.57) | 0.882 |
| PTH | e′ septal | primary | 173 | −0.23 (−0.89 to 0.44) | 0.509 |
| PTH | e′ lateral | primary | 175 | −0.12 (−0.66 to 0.43) | 0.677 |
| PTH | LA volume index | primary | 157 | 0.06 (−0.66 to 0.77) | 0.877 |
| PTH | E/A (derived) | primary | 175 | −0.66 (−1.14 to −0.19) | 0.006 |
| PTH | E/e′ (average) | prespecified | 172 | 0.03 (−0.60 to 0.66) | 0.929 |
| PTH | e′ septal | prespecified | 173 | −0.31 (−0.99 to 0.37) | 0.375 |
| PTH | e′ lateral | prespecified | 175 | −0.19 (−0.73 to 0.35) | 0.492 |
| PTH | LA volume index | prespecified | 157 | 0.21 (−0.61 to 1.03) | 0.611 |
| PTH | E/A (derived) | prespecified | 175 | −0.64 (−1.15 to −0.13) | 0.014 |
| FGF23 | E/e′ (average) | primary | 172 | −0.09 (−0.28 to 0.11) | 0.377 |
| FGF23 | e′ septal | primary | 173 | 0.06 (−0.08 to 0.20) | 0.438 |
| FGF23 | e′ lateral | primary | 175 | 0.23 (0.07 to 0.39) | 0.004 |
| FGF23 | LA volume index | primary | 157 | −0.05 (−0.22 to 0.13) | 0.619 |
| FGF23 | E/A (derived) | primary | 175 | 0.00 (−0.15 to 0.15) | 0.982 |
| FGF23 | E/e′ (average) | prespecified | 172 | −0.06 (−0.25 to 0.13) | 0.514 |
| FGF23 | e′ septal | prespecified | 173 | 0.04 (−0.10 to 0.18) | 0.571 |
| FGF23 | e′ lateral | prespecified | 175 | 0.22 (0.06 to 0.38) | 0.007 |
| FGF23 | LA volume index | prespecified | 157 | 0.00 (−0.19 to 0.19) | 0.997 |
| FGF23 | E/A (derived) | prespecified | 175 | 0.01 (−0.15 to 0.17) | 0.920 |
| Age (positive control) | E/e′ (average) | primary | 172 | 0.042 (0.023 to 0.062) | <0.001 |
| Age (positive control) | e′ septal | primary | 173 | −0.109 (−0.139 to −0.080) | <0.001 |
| Age (positive control) | e′ lateral | primary | 175 | −0.142 (−0.172 to −0.112) | <0.001 |

**Supplementary Table 10C. Adjusted LV mass index contrasts from the spline model and by PTH reference-limit group.**

| Contrast | Cohort percentile | Estimate (95% CI), $g/m^2$ |
| --- | --- | --- |
| PTH 100 vs 65 pg/ml | p59 | −0.14 (−3.44 to 3.16) |
| PTH 150 vs 65 pg/ml | p81 | 1.35 (−3.49 to 6.18) |
| PTH 200 vs 65 pg/ml | p90 | 5.15 (0.14 to 10.15) |
| PTH 300 vs 65 pg/ml | p96 | 12.00 (5.95 to 18.06) |
| PTH 1–2 × upper reference limit (216 echocardiograms, 121 patients) | | −0.18 (−4.26 to 3.90) |
| PTH 2–4 × upper reference limit (90 echocardiograms, 63 patients) | | 3.87 (−0.98 to 8.72) |
| PTH above 4 × upper reference limit (29 echocardiograms, 24 patients) | | 15.65 (7.29 to 24.02) |

**Supplementary Table 11. Data sources.** ENCODE experiment and file accessions used for the signal tracks, methylomes, heart Hi-C loop calls and human developmental RNA-seq quantifications in this study (human GRCh38; mouse mm10), with the number of files used per track. *Provided as sheet ‘Table 11’ of Supplementary_Tables_2-6_and_11.xlsx.*
